# Multimodal organ aging clocks from routine chest computed tomography

**DOI:** 10.64898/2026.12.10.26369992

**Authors:** Anqi Li, Zhixuan Ge, Jiarong Qian, Kexin Geng, Hanwen Xu, Mohammad Alkhaleefah, Budhaditya Bose, Khurram Nasir, Sadeer Al-Kindi, Wei Qiu

**Affiliations:** Department of Electrical and Computer Engineering, Rice University, Houston, TX, USA; University of Pennsylvania, Philadelphia, PA, USA; Houston Methodist DeBakey Heart & Vascular Center, Houston, TX, USA; Houston Methodist–Rice Digital Health Institute, Houston, TX, USA

## Abstract

Biological age captures how fast a person ages beyond chronological age (CA), and organ ages can point to the organ systems that drive disease risk. Chest computed tomography (CT), performed in millions of people each year, images most organs of the chest and upper abdomen in a single scan. Here we developed TomoClock, a multimodal deep-learning age clock for ten organs, using 46,344 chest CT scans with the radiology report sentences that describe each organ, and applied it to CT alone. Organ ages correlated with CA at 0.80 to 0.95, and the global TomoClock age, which combines the ten organ ages, at 0.96. Organ age gaps tracked findings in their own organ, detecting cardiomegaly from the heart age gap with an area under the curve of 0.857 and arterial wall calcification from the aortic age gap with 0.921. In the National Lung Screening Trial, an external cohort, organ age gaps captured the risk of death from their own organ system, and participants with seven or more aged organs had a higher mortality risk than those with none, with a hazard ratio of 3.18. Across three annual CTs, the aging rate of organs further stratified the risk of death. Deployed in real-world care at Houston Methodist, a large US hospital system, on 43,581 cardiac CT scans, the global TomoClock age correlated with CA (Pearson r = 0.84) and added prognostic value beyond CA, raising the C-index for heart failure from 0.710 to 0.734 and for all-cause mortality from 0.762 to 0.787. TomoClock thus measures the age and aging rate of each organ, identifying people at high risk and turning every scan into an opportunity for organ-targeted prevention.

---

Age is the main risk factor for most chronic diseases [1, 2], yet people of the same age differ in how fast they age. Biological age captures this difference. It is linked to disease and death beyond chronological age (CA) and identifies people at high risk before disease appears [3–5]. Aging is not uniform within a person. Organs age at different rates [6–8], and each organ’s age is tied to its own diseases, with an older heart linked to heart failure and an older lung to chronic obstructive pulmonary disease [9, 10]. Organ-specific biological age could therefore reveal where a person’s risk lies and where prevention should act [8, 11].

Biological age has been estimated from DNA methylation [3, 4, 12], clinical biomarkers [8, 13], plasma proteins [9–11], metabolites [14, 15], magnetic resonance imaging (MRI) [16–18] and health examination reports [19]. For organ aging, these approaches face three limitations. First, they capture each organ only indirectly or in part. Most epigenetic clocks give one age for the whole body [3, 12], proteomic clocks infer the organ from tissue-enriched gene expression [9] and MRI clocks reduce each organ to predefined imaging-derived phenotypes [18], so none sees structural signs such as calcification or emphysema. Second, most require specialized blood tests or imaging protocols outside routine care. Third, they are therefore rarely repeated in the same person, so the aging rate, which relates to survival beyond a single measurement [20, 21], is seldom tracked. Measuring organ aging at scale requires routine data that show each organ directly.

Chest computed tomography (CT) is among the most frequent imaging examinations [22] and is routinely acquired in real-world care for diagnosis, cancer staging and lung-cancer screening [23, 24]. A single scan images the heart, aorta, lungs, thoracic skeleton and adipose tissue, together with parts of the liver, spleen, kidneys and pancreas. With age, these organs accumulate structural changes visible on CT, such as coronary and aortic calcification, emphysema and changes in the density of muscle, fat and bone. Each of these changes is associated with disease and death [25–30], but in practice they are reported as separate findings rather than as the age of the organ.

Previous CT aging studies derived a single risk score from automated abdominal measurements [31], estimated a single age per scan [32, 33] or, more recently, built organ-level clocks from chest CT [34]. None of these learns from radiology reports, which describe the findings in each organ and are a largely untapped source of organ-level supervision.

Here we developed TomoClock (Fig. 1), a multimodal age clock for ten organs of the chest and upper abdomen, together with a global TomoClock age that combines the ten organ ages. The key idea is to use the radiology report as organ-level supervision: during training, each clock aligns its organ’s CT image with the report sentences that describe that organ, tying organ age to the findings radiologists describe; at inference, it needs the CT image alone. We built TomoClock from 46,344 chest CT scans in CT-RATE [35] and evaluated it on two types of CT not seen in training: low-dose screening CT of 18,989 participants in the National Lung Screening Trial (NLST) [24, 36] and CT acquired for coronary artery calcium (CAC) scoring, the most widely used CT measure of coronary risk [37, 38], in a retrospective cohort of 41,409 patients at a large US hospital.

**Fig. 1.**
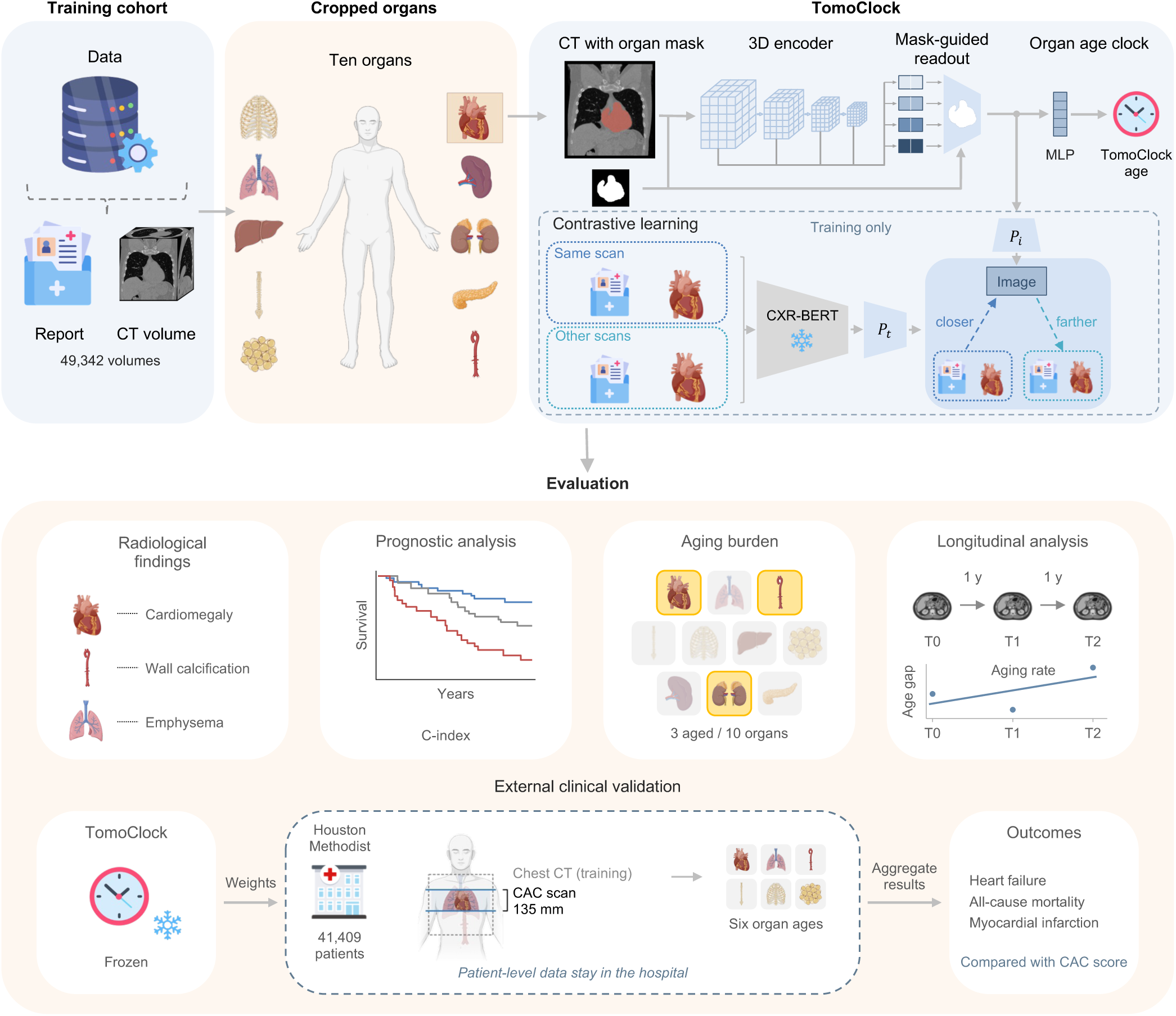
Study design and TomoClock. Ten organ clocks were trained on CT-RATE diagnostic chest CT with radiology reports (41,711 training, 4,633 validation and 2,998 test volumes). Each clock encodes one organ, isolated by its TotalSegmentator mask, with a three-dimensional Swin encoder and a mask-guided multiscale readout, and is trained to estimate chronological age (CA). During training only, a contrastive loss aligns the organ representation with the report sentences that describe the organ. The clocks were applied to NLST low-dose screening CT (18,989 participants at T0, of whom 12,182 had valid estimates for all ten organs at T0, T1 and T2), and organ age gaps were related to radiological findings (Fig. 2) and to mortality and its causes from a single CT (Fig. 3) and from longitudinal CT (Fig. 4), and TomoClock was deployed in real-world clinical care at a large US hospital (Fig. 6).

In the CT-RATE test set, estimated organ ages correlated with CA at 0.80 to 0.95. The heart age gap detected cardiomegaly with an AUROC of 0.857 and coronary artery calcification with 0.906, and the aortic age gap detected arterial wall calcification with 0.921. In NLST, each cause of death was best captured by its own organ: added to CA, the aortic age gap reached a C-index of 0.706 for cardiovascular mortality and the lung age gap 0.750 for respiratory mortality. Participants with seven or more aged organs had a higher risk of death than those with none, with a hazard ratio of 3.18. In longitudinal analysis of three annual screening CTs, participants in the fastest quartile of the aging rate had a higher mortality risk than those in the slowest quartile, with a hazard ratio of 1.30. To interpret TomoClock, we computed saliency maps and found that it relied on the same anatomical regions of each participant’s organs across longitudinal CT. Finally, on 43,581 CAC scoring CT scans from the hospital, which differ from the training CT in acquisition and cover only part of the chest, the global TomoClock age correlated with CA at 0.84, and adding the global TomoClock age gap to CA and the CAC score increased the C-index for heart failure from 0.714 to 0.733, showing that TomoClock generalizes to a different type of CT in real-world care.

Because chest CT is already performed in millions of patients each year [39], TomoClock can estimate the biological age of individual organs directly from routine scans, without additional tests or clinical history. Deployed on site within existing hospital workflows, it offers a practical route to organ-targeted prevention in both screening programs and everyday clinical care.

## Results

### Multimodal design of TomoClock and study cohorts

TomoClock consists of ten multimodal organ age clocks, one each for the heart, lungs, aorta, thoracic vertebrae, ribs, liver, spleen, kidneys, pancreas and adipose tissue, and a global TomoClock age, a weighted combination of the ten organ ages fitted to CA that summarizes whole-body aging (Fig. 1). Each clock is trained on two modalities, the CT image of one organ, segmented with TotalSegmentator [40], and the radiology report sentences that describe that organ (Methods). A Swin Transformer encodes the organ, a contrastive loss aligns this representation with the report sentences, and the clock outputs the organ-specific biological age from the aligned representation. Reports are needed only for training; at inference, TomoClock requires the CT image alone.

We evaluated the ten TomoClock organ ages and the global TomoClock age at three levels (Fig. 1 and Methods). At the individual organ level, the TomoClock organ age gap indicates whether an organ appears older or younger than expected. Gaps above +5 years and below −5 years defined an organ as Accelerated (aged) or Resilient, respectively, with intermediate values defined as Proportionate. Across organs, the number of aged organs reflects an individual’s systemic aging burden. Longitudinally, the aging rate, measured as the annual change in the difference between predicted age and CA across serial CTs, captures how rapidly each organ ages.

We trained TomoClock on 41,711 non-contrast chest CT volumes from 17,991 patients in CT-RATE [35], a diagnostic dataset with radiology reports from Istanbul (median age 45 years, interquartile range 34–61; 42.5% women), and selected each clock on a validation set of 4,633 volumes from 1,999 other patients. Internal evaluation was performed on the held-out test set comprising 2,998 volumes from 1,303 patients (median age 45 years, range 18–96; 44.4% women). For external validation, we applied TomoClock to low-dose screening CTs from the National Lung Screening Trial (NLST) [24, 36], acquired across 33 US centers. Among 25,806 participants with a baseline (T0) scan, 18,989 had age estimates for all ten organs and complete clinical records (Methods and Extended Data Fig. 1b); this cohort had a mean age of 61.3 years (s.d. 5.0; enrollment age 55–74 years), with 40.7% women and 48.9% current smokers. Over a median follow-up of 12.3 years, 3,598 participants died, including 859 from cardiovascular causes, 518 from respiratory diseases and 801 from lung cancer. Of this cohort, 12,182 participants had age estimates for all ten organs at all three annual screening rounds (T0, T1 and T2; Extended Data Table 1). Across these datasets, we evaluated the accuracy of TomoClock age, associations with radiological findings and all-cause or cause-specific mortality, the aging rate across longitudinal CT, and the interpretability of TomoClock with saliency maps.

To evaluate TomoClock in real-world clinical care, we further applied it at Houston Methodist, a large hospital system in the US, to 43,581 non-contrast CT scans acquired between 2016 and 2026 for coronary artery calcium (CAC) scoring in 41,409 patients (median age 58 years, interquartile range 50–66; 45.9% women). These scans cover only part of the chest, so six organs were analyzed: the heart, lungs, aorta, thoracic vertebrae, ribs and adipose tissue. Of these patients, 21,565 were followed for a median of 3.1 years (interquartile range 1.7–5.0; Supplementary Table 6), during which 535 developed heart failure and 828 atrial fibrillation, 267 had a myocardial infarction and 114 died.

### TomoClock organ ages are accurate, mutually independent and capture organ-specific disease

We first assessed the accuracy of TomoClock. In the held-out CT-RATE test set, the global TomoClock age correlated with CA at 0.96, with a mean absolute error (MAE) of 3.6 years, and the ten organ ages at 0.80 to 0.95, with MAEs from 4.3 years for the lungs and adipose tissue to 7.8 years for the kidneys (Fig. 2a). In the external NLST cohort, the global age had an MAE of 5.1 years (Extended Data Fig. 1c). We next asked whether organs within the same person age at different rates. TomoClock organ age gaps were only weakly correlated, with median pairwise correlations of 0.39 in CT-RATE and 0.30 in NLST (Fig. 2b), indicating that each organ provides distinct information.

**Fig. 2.**
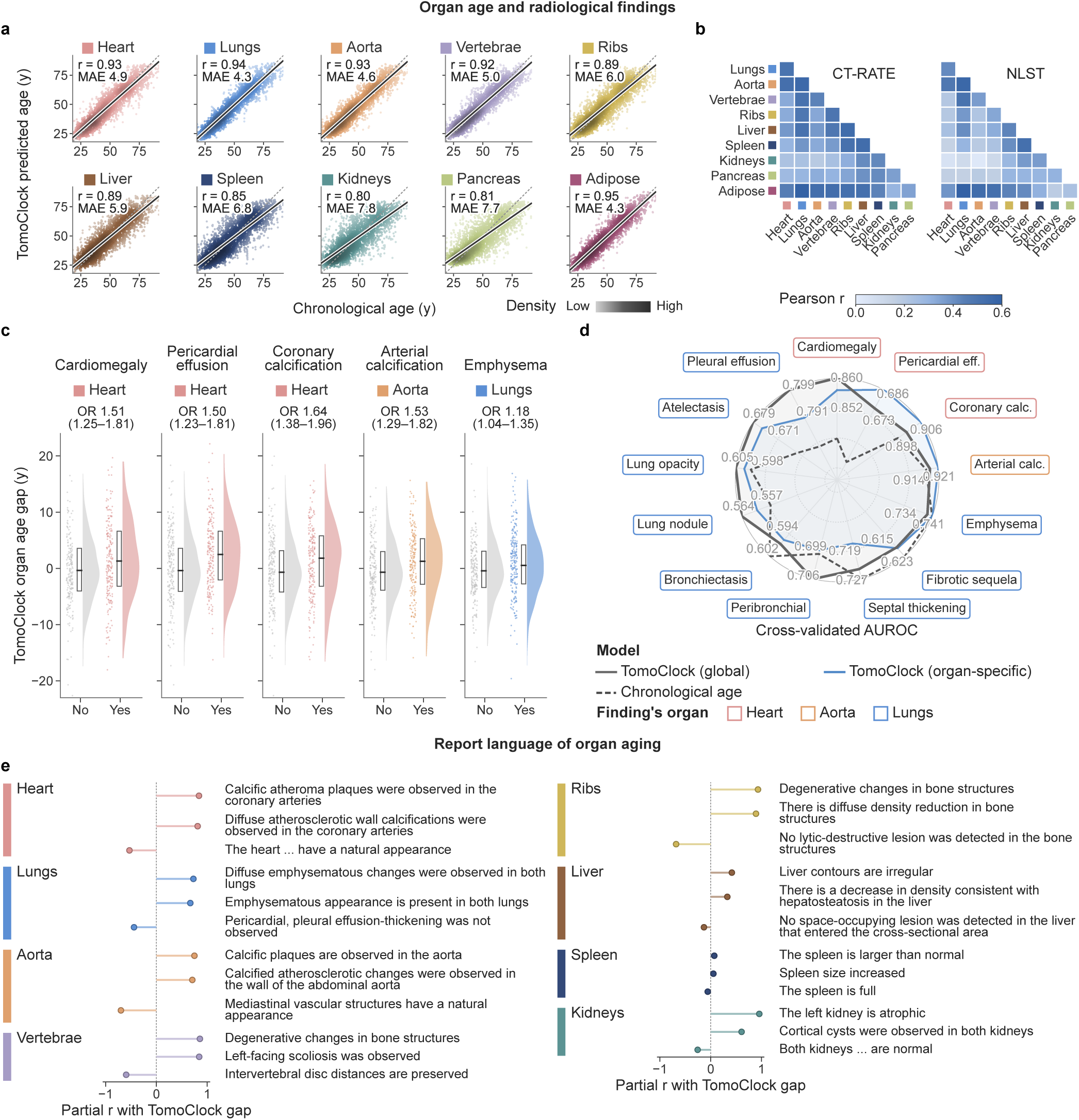
TomoClock organ ages are accurate, mutually independent and capture organ-specific disease. **a**, Predicted age against chronological age (CA) for each organ clock in the CT-RATE test set (2,834–2,998 volumes per organ). Points are colored by local density, the solid line is a least-squares fit and the dashed line identity, with integer ages jittered by up to *±*0.5 years. **b**, Pearson correlation between organ age gaps in the CT-RATE test set (left; 2,747 volumes with all ten organs valid) and at NLST T0 (right; 18,989 participants). **c**–**e**, CT-RATE test set, 2,998 volumes from 1,303 patients. **c**, Matched-organ age gaps in scans without and with the five findings in the matched organ (the four cardiovascular findings and emphysema), with odds ratios (ORs) per standard deviation (s.d.) as in Extended Data Fig. 2c. Half-violins show densities, boxes the median and interquartile range, and points 200 random scans per group. **d**, Area under the receiver operating characteristic curve (AUROC) for the 13 findings with an anatomically matched organ, by patient-grouped tenfold cross-validation in the 2,747 volumes with all ten gaps. Dashed, CA alone. Solid, CA with the global TomoClock age gap or with the gap of the finding’s organ. Each spoke has its own scale (Methods), with numbers giving the values at the outer two rings. Box outlines mark the finding’s organ. **e**, For each organ, the two abnormal report sentences most closely linked to an older-looking organ and the sentence most closely linked to a younger-looking organ (Methods).

We then asked whether organ age gaps were associated with radiological findings in the same organ. Using logistic regression adjusted for CA, we related the ten organ age gaps to 16 radiological findings labeled in CT-RATE [35]. The anatomically matched organ ranked first for coronary artery calcification, arterial wall calcification and emphysema, and among the top three for cardiomegaly and pericardial effusion (Fig. 2c and Extended Data Fig. 2c). The heart age gap was associated with cardiomegaly (odds ratio (OR) per standard deviation (s.d.) 1.51, 95% confidence interval (CI) 1.25–1.81), pericardial effusion (OR 1.50, 95% CI 1.23–1.81) and coronary artery calcification (OR 1.64, 95% CI 1.38–1.96), the aortic age gap with arterial wall calcification (OR 1.53, 95% CI 1.29–1.82) and the lung age gap with emphysema (OR 1.18, 95% CI 1.04– 1.35; Fig. 2c). After adjustment for the other nine organ age gaps, the associations of the heart age gap with coronary artery calcification (OR 1.57, 95% CI 1.28–1.92) and of the aortic age gap with arterial wall calcification (OR 1.55, 95% CI 1.25–1.93) remained significant (Extended Data Fig. 2a), indicating that these associations were specific to the organ. In patient-grouped tenfold cross-validation, adding the heart age gap to CA increased the AUROC for cardiomegaly from 0.845 to 0.857 and for pericardial effusion from 0.649 to 0.686. Models with the heart and aortic age gaps detected coronary artery calcification and arterial wall calcification with AUROCs of 0.906 and 0.921 (Fig. 2d and Extended Data Fig. 2b).

Finally, we examined whether report alignment rendered the organ representations interpretable in radiological terms. Because organ images and report sentences share a joint embedding space, we could directly query which radiological descriptions most closely aligned with an older-looking organ. The top-retrieved sentences captured coronary calcification for the heart, aortic calcific plaques for the aorta, degenerative changes for the vertebrae and ribs, emphysema for the lungs, renal atrophy and cortical cysts for the kidneys and an irregular contour for the liver (Fig. 2e). Moreover, each organ representation accurately matched its corresponding scan report: a sentence from the paired report ranked among the top ten closest test-set sentences in 56% to 85% of scans across eight organs, compared with 1% to 6% expected by chance (Extended Data Fig. 3a). An older-looking organ was also more frequently documented as abnormal in the clinical report, with ORs ranging from 1.28 to 1.88 per s.d. increase in the organ age gap across five organs (Extended Data Fig. 3b).

### TomoClock captures organ-specific mortality and cumulative multi-organ aging risk

We then evaluated whether TomoClock captures mortality risk in NLST. In tenfold cross-validation, adding the global TomoClock age gap to CA increased the C-index from 0.645 to 0.674 for all-cause mortality, from 0.657 to 0.700 for cardiovascular mortality and from 0.692 to 0.750 for respiratory mortality (Fig. 3a and Extended Data Fig. 4a). We then used a clinical model of 17 risk factors that covers the predictors of the PLCOm2012 lung-cancer risk model [41] (Methods). Adding the global TomoClock age gap to this model increased the C-index from 0.710 to 0.721 for all-cause mortality (gain 0.010, 95% CI 0.007–0.014), from 0.738 to 0.755 for cardiovascular mortality (gain 0.017, 95% CI 0.010–0.024) and from 0.802 to 0.821 for respiratory mortality (gain 0.019, 95% CI 0.011–0.028; Fig. 3a and Extended Data Fig. 4b), and by 0.008 for lung-cancer mortality and lung-cancer incidence (95% CIs 0.003–0.012 and 0.002–0.013), indicating that a single chest CT carries prognostic information beyond established clinical risk factors.

**Fig. 3.**
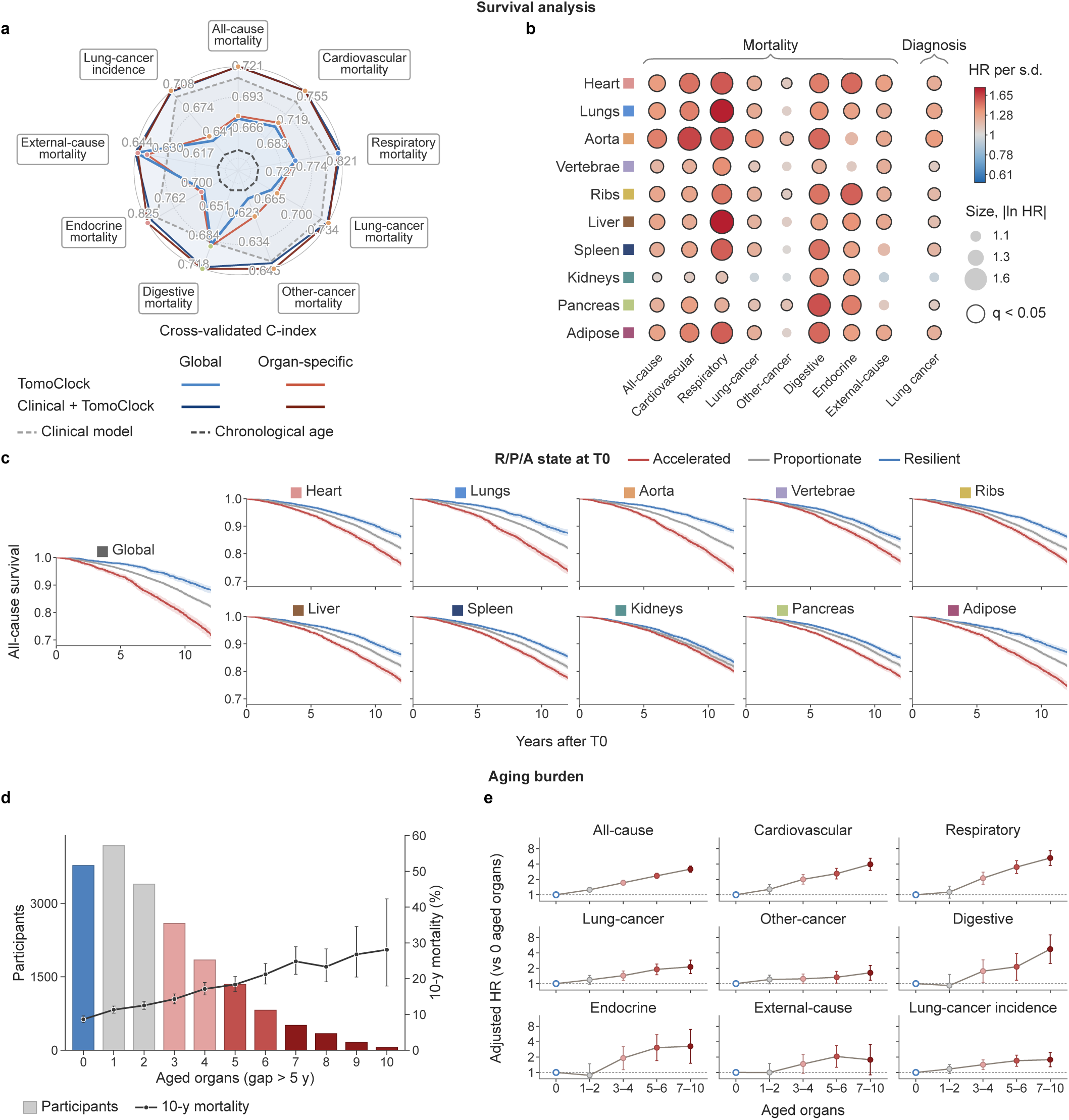
TomoClock captures organ-specific mortality and cumulative multi-organ aging risk. Analyses include 18,989 NLST participants followed for a median of 12.3 years, during which 3,598 died. **a**, Cross-validated C-index of Cox models for each outcome. Dashed lines show the two reference models: chronological age (CA) alone and a clinical model of 17 risk factors (Methods). Solid lines show each reference model with the global TomoClock age gap (blue) or with the age gap of the best-performing organ (red) added; light lines build on CA and dark lines on the clinical model. A dot in the organ’s color marks that organ, and Extended Data Fig. 4 gives every organ. Spokes are scaled as in Fig. 2d. **b**, Hazard ratios (HRs) per s.d. of each organ age gap, adjusted for CA. Outlines, Benjamini–Hochberg *q* < 0.05. **c**, Kaplan–Meier survival curves (the proportion of participants alive over time) by Resilient (gap below −5 years), Proportionate or Accelerated (above +5 years) state at T0. **d**, Participants (bars) and 10-year mortality (line) by number of aged organs (gap above +5 years). **e**, HRs by number of aged organs relative to none, adjusted for CA. Bands and error bars, 95% CIs.

We next asked whether TomoClock captured each cause of death best through the organ in which it arises. Added to CA, the aortic age gap gave the highest C-index among single organs for all-cause mortality, 0.676, similar to the global TomoClock age gap (0.674) and above all other organs. For cause-specific mortality, the organ of origin performed best: the aortic age gap reached 0.706 for cardiovascular mortality, compared with 0.685 for the heart age gap, and the lung age gap reached 0.750 for respiratory mortality, compared with 0.733 for the aortic age gap (Fig. 3a and Extended Data Fig. 4a). The pancreatic age gap gave the highest C-index for digestive mortality, 0.692, against 0.626 for CA. Added to the clinical model, the aortic and lung age gaps reached C-indices of 0.755 for cardiovascular mortality and 0.817 for respiratory mortality (Extended Data Fig. 4b). Hazard ratios (HRs) per s.d. of each organ age gap, adjusted for CA, showed the same pattern (Fig. 3b). The aortic age gap was most strongly associated with cardiovascular and all-cause mortality (HR 1.64, 95% CI 1.52–1.76, and HR 1.43, 95% CI 1.38–1.48), followed by the heart age gap for cardiovascular mortality (HR 1.48, 95% CI 1.38–1.59). Respiratory mortality was most strongly associated with the lung and liver age gaps (HR 1.79, 95% CI 1.63–1.95, and HR 1.79, 95% CI 1.63–1.97), and digestive mortality with the pancreatic age gap (HR 1.59, 95% CI 1.30–1.95). The rib age gap, although the ribs are rarely the focus of chest CT reading, was associated with all-cause and lung-cancer mortality and with lung-cancer incidence (HRs 1.27, 1.22 and 1.17). Kaplan–Meier curves separated the three states, Accelerated, Proportionate and Resilient, for the global TomoClock age gap and for every organ, with Proportionate participants in between (Fig. 3c). Ten-year all-cause mortality was 20.9% when the global TomoClock age gap was Accelerated and 8.5% when it was Resilient. Among single organs, the corresponding values were 19.6% versus 8.5% for the aorta, 20.2% versus 9.4% for the lungs and 17.9% versus 9.9% for the heart.

Finally, the number of organs that age faster than expected reflects a person’s overall health, and in proteomic studies it tracks mortality [10]. We therefore counted the aged organs of each participant from TomoClock and asked whether mortality risk rises with this number. Ten-year all-cause mortality rose sharply from 8.6% (95% CI 7.8–9.6) in participants with no aged organs to 24.8% (22.3–27.6) in participants with seven or more (Fig. 3d and Extended Data Fig. 5a; log-rank *P* = 2.6 × 10^−81^). Combinations that included the aorta carried the highest mortality, such as the aorta and pancreas together (24.2%) or the aorta alone (21.3%; Extended Data Fig. 5b). After adjustment for CA, HRs for all-cause mortality relative to individuals with no aged organs were 1.25, 1.72, 2.35 and 3.18 for those with 1–2, 3–4, 5–6 and *≥*7 aged organs, respectively (Fig. 3e). This graded, burden-dependent increase held across every disease-related endpoint and was steepest for respiratory (HR 5.25, 95% CI 3.77– 7.32), digestive (HR 4.74, 95% CI 2.49–9.02) and cardiovascular mortality (HR 3.95, 95% CI 3.01–5.19) among participants with seven or more aged organs, compared with lung-cancer mortality, other-cancer mortality and incident lung cancer (HRs 1.63–2.13), demonstrating that clinical risk accumulates progressively across aged organs.

### Longitudinal TomoClock aging rates add prognostic value beyond a single scan

We then applied TomoClock to the three annual screening CTs in NLST to first evaluate the within-individual stability of repeated estimates. Across participants, organ age gaps measured two years apart at T0 and T2 were strongly correlated, ranging from *r* = 0.66 to 0.85 across individual organs and reaching *r* = 0.89 for the global TomoClock age gap (Extended Data Fig. 6a and Supplementary Fig. 1). Over the same two-year interval, the estimated age of each organ increased by 0.81 (kidneys) to 1.00 (ribs) years per year on average, closely tracking the expected chronological progression of 1 year per year, indicating that TomoClock consistently captures organ aging across serial scans.

We next evaluated whether the aging rate adds prognostic value beyond a single baseline scan. We computed the aging rate for each organ as the annual change in its organ age gap across the three annual CTs (Fig. 4a) and initiated follow-up from the T2 visit among the 12,181 surviving participants, of whom 1,919 subsequently died. We first stratified participants by tertiles of the baseline global TomoClock age gap at T0 and the global aging rate. Compared with participants in the middle tertile for both metrics, those in the older-looking T0 tertile who also had the fastest aging rate had a markedly higher risk of death (HR 1.76, 95% CI 1.46–2.13). Within every T0 tertile, the fastest aging rate carried the highest risk, and among older-looking participants risk rose steadily from HR 1.33 for the slowest to 1.76 for the fastest rate (Fig. 4b).

**Fig. 4.**
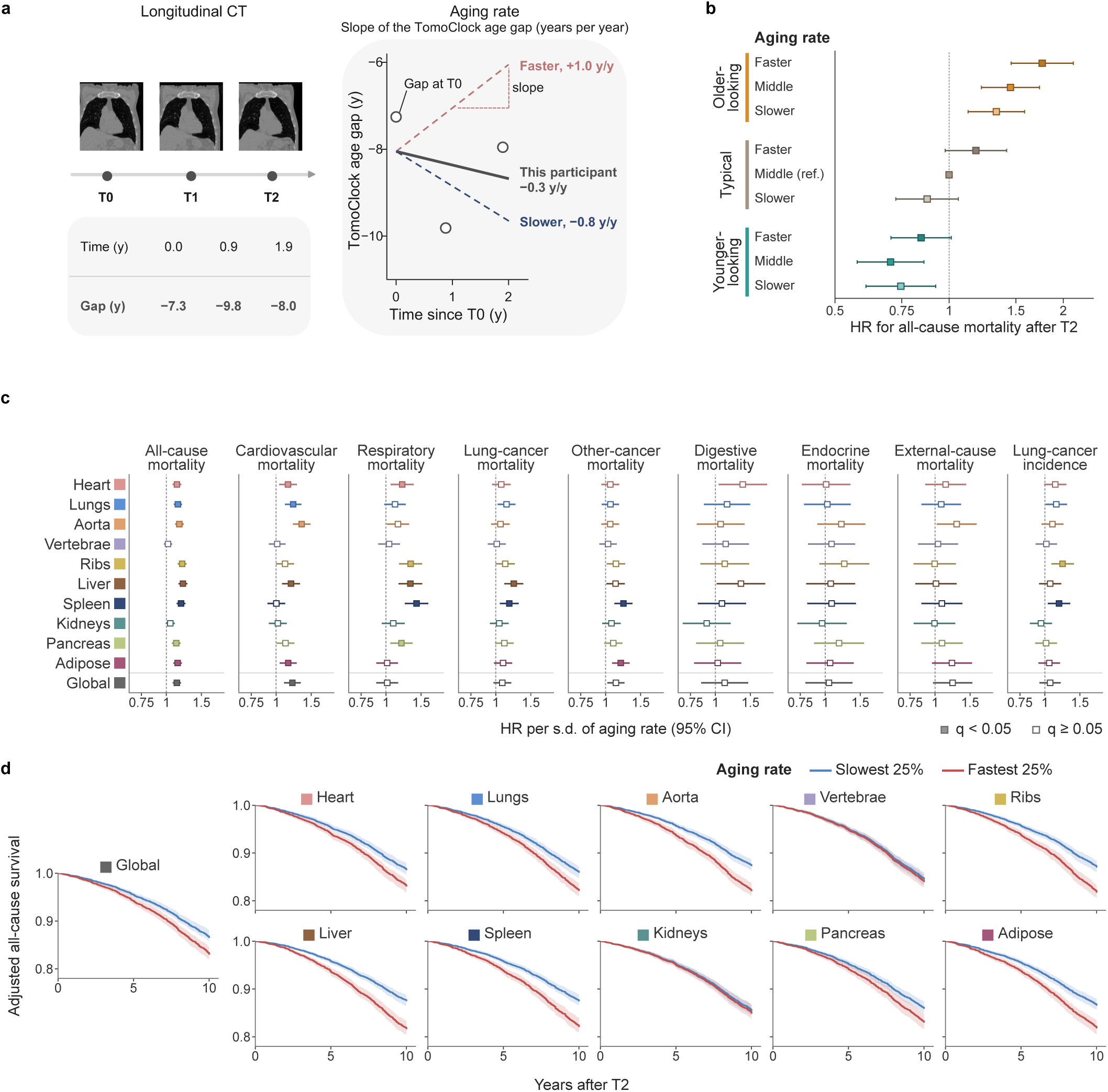
Longitudinal TomoClock aging rates add prognostic value beyond a single scan. Analyses include the 12,182 NLST participants with age estimates for all ten organs at T0, T1 and T2; the 12,181 alive at T2 were followed from the T2 CT, during which 1,919 died. **a**, How the aging rate is derived, shown for one participant. Left, the time since T0 and the global TomoClock age gap at the T0, T1 and T2 CTs. Right, the age gap over time; the slope of the fitted line is the aging rate (−0.3 years per year). Dashed lines show a faster and a slower rate for comparison. **b**, Hazard ratios (HRs) for all-cause mortality by thirds of the global TomoClock age gap at T0 and of its aging rate, relative to typical participants with a middle aging rate, adjusted for CA. **c**, HRs per s.d. of the aging rate of each organ age gap and of the global TomoClock age gap, adjusted for CA and the gap at T0 (lung-cancer incidence: 12,114 participants without a diagnosis at T2). Filled squares, Benjamini–Hochberg *q <* 0.05. **d**, Survival curves (the proportion of participants alive over time) for the slowest and fastest 25% of the aging rate, adjusted for CA and the gap at T0 by Cox models. Error bars and bands, 95% CIs.

We then analyzed the aging rate of each organ as a continuous measure. After adjustment for CA and the baseline organ age gap at T0, a faster aging rate remained independently associated with all-cause mortality across eight organs, with HRs per s.d. ranging from 1.12 for the pancreas to 1.21 for the liver, and with the global aging rate (HR 1.13; Fig. 4c), indicating that how fast an organ ages carries prognostic information beyond how old it appears at baseline. Faster aging rates were also associated with cardiovascular mortality across five organs and respiratory mortality across five, showing the strongest associations in the aorta for cardiovascular mortality (HR 1.34, 95% CI 1.21–1.49) and in the spleen for respiratory mortality (HR 1.42, 95% CI 1.24–1.63). Under the same adjustment, participants in the fastest quartile of the global aging rate had an adjusted 10-year post-T2 mortality of 16.9%, compared with 13.4% in the slowest quartile (HR 1.30, 95% CI 1.13–1.48), and the fastest quartile was associated with significantly higher mortality for eight of the ten organs, with HRs from 1.24 for the pancreas to 1.55 for the liver (Fig. 4d).

Finally, to identify which anatomical regions of each organ TomoClock used to estimate its age, we computed saliency maps with integrated gradients [42] on the T0, T1 and T2 CTs of the same participants (Methods). A saliency map highlights the voxels that most raise or lower the estimated age. For the lung clock, these voxels concentrated at the lung bases and along the mediastinal border, and for the vertebral clock on the vertebral bodies (Fig. 5). If TomoClock captures stable anatomical features, saliency maps of the same organ should be more consistent across serial scans from the same person than across scans from different individuals. This held for every organ (*P <* 0.001): after spatial registration of the scans, maps from two scans of the same participant correlated at a median of 0.54 for the heart, 0.46 for the lungs and 0.40 for the thoracic vertebrae, compared with 0.27, 0.10 and 0.16 for scans of different participants (Extended Data Fig. 6b), and the top 10% most salient voxels similarly showed greater overlap within than between participants (Extended Data Fig. 6c). Maps of scans two years apart were nearly as similar as those one year apart (0.50 and 0.54 for the heart), indicating that TomoClock relied on the same regions of each participant’s organ over time.

**Fig. 5.**
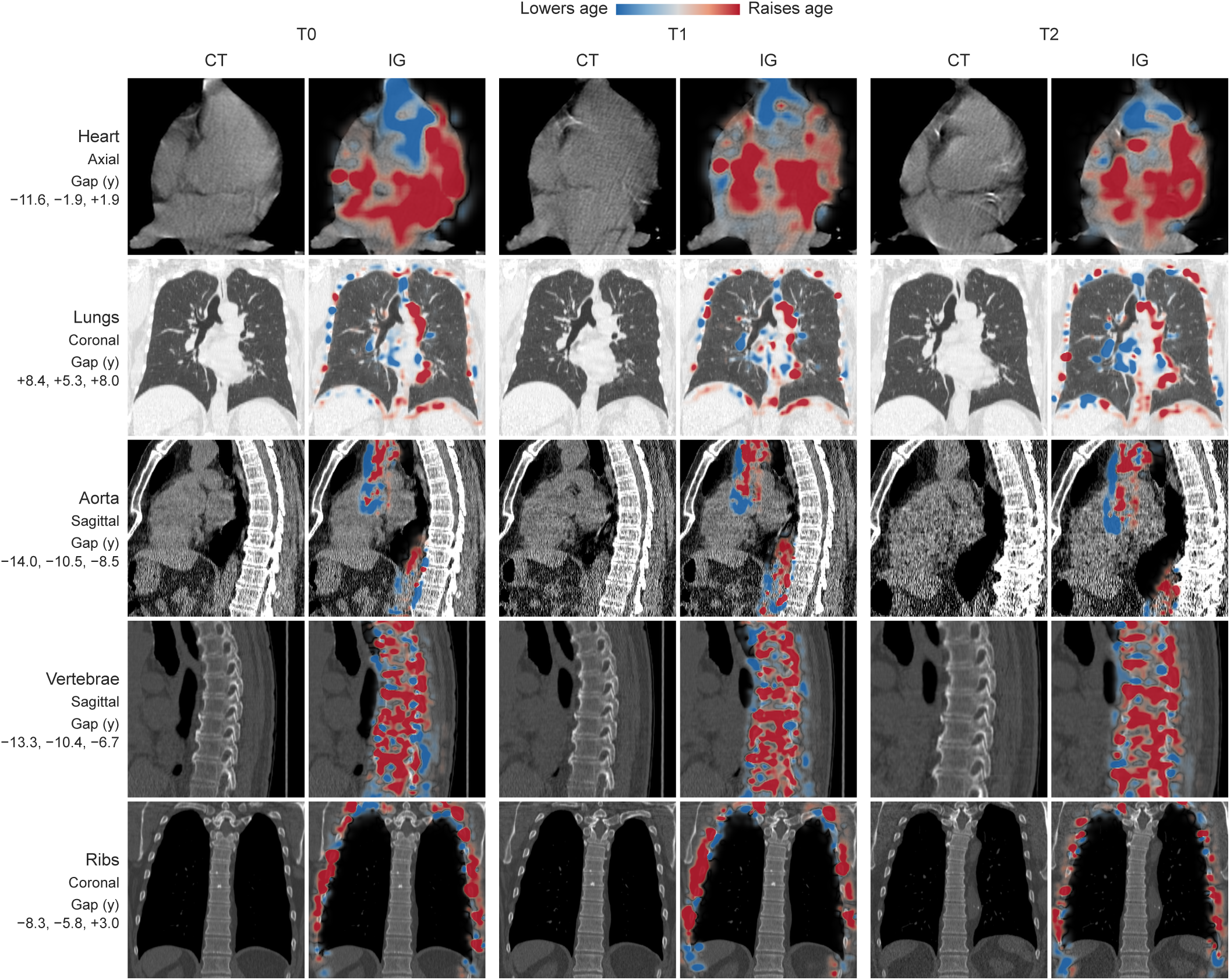
TomoClock relies on the same anatomical regions of each organ across longitudinal CT. Integrated gradients (IG) saliency maps of the predicted age on the T0, T1 and T2 screening CTs of one NLST participant per organ (heart, axial; lungs, coronal; aorta and vertebrae, sagittal; ribs, coronal). Each pair shows the CT and the same section overlaid with its saliency map. Red raises and blue lowers the predicted age, on one color scale per participant. Numbers give the predicted age minus chronological age at T0, T1 and T2. Each row shows one participant (Methods).

### TomoClock adds prognostic value in real-world clinical care

To evaluate TomoClock in real-world clinical care, we applied it to the cardiac CT scans of the hospital cohort described above (Fig. 6a). These scans target the heart and cover a median of 135 mm of the chest, so the kidneys and pancreas lie mostly outside the field and the liver and spleen are only partly imaged (Methods). TomoClock therefore estimated the age of six organs, the heart, lungs, aorta, thoracic vertebrae, ribs and adipose tissue, with valid estimates in nearly all patients and for the ribs in 98%. Despite this narrower field, the global TomoClock age correlated with CA at 0.84, with an MAE of 7.4 years (Fig. 6b).

**Fig. 6.**
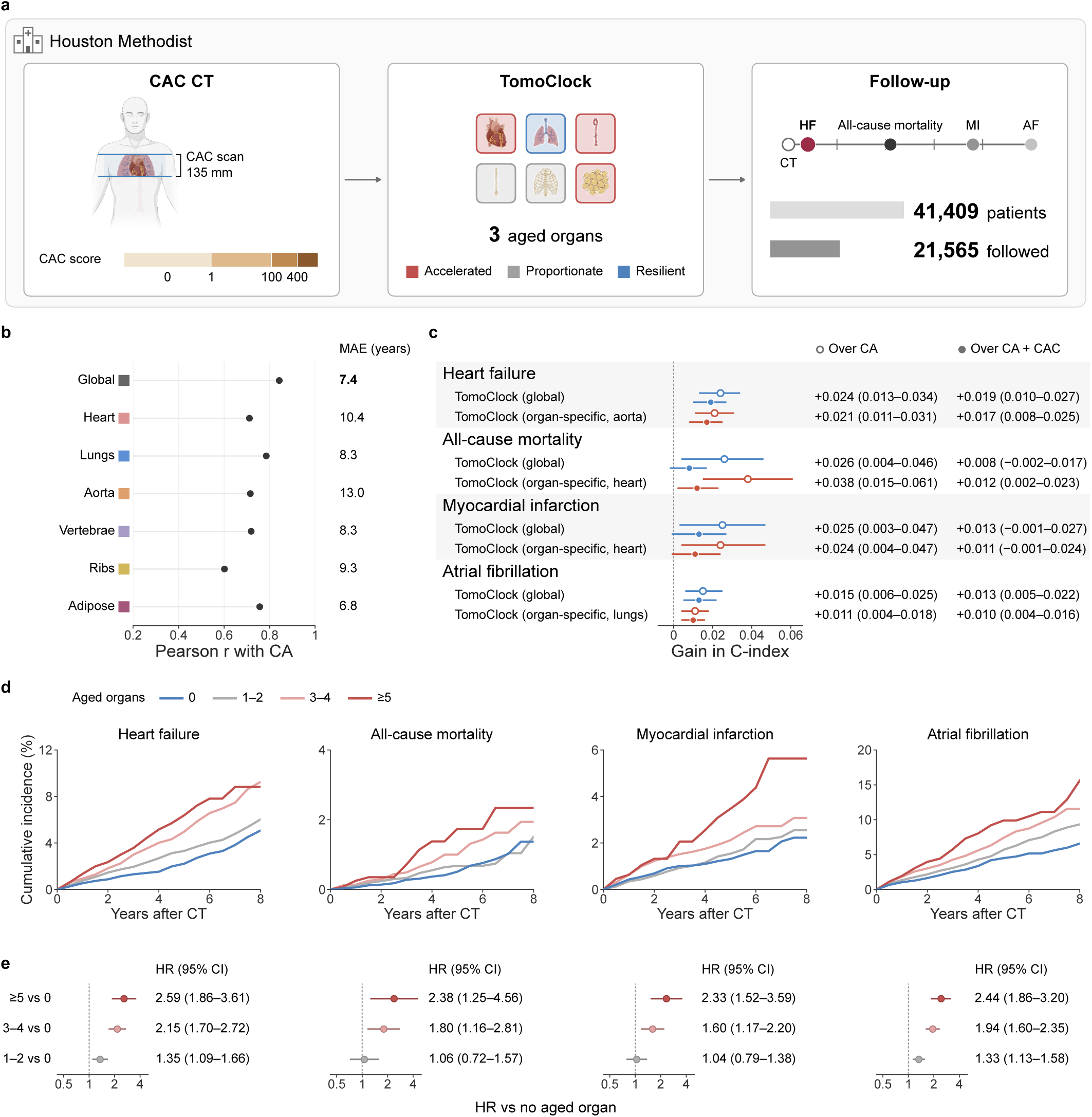
TomoClock adds prognostic value in real-world clinical care. Patients undergoing coronary artery calcium (CAC) CT at Houston Methodist. **a**, Study workflow: cardiac CT at the hospital, TomoClock organ ages and follow-up for outcomes. Left, the CAC scan field (median 135 mm) and the distribution of CAC scores in the outcome cohort. Middle, a schematic patient with three Accelerated organs (age gap above +5 years); colors mark Accelerated, Proportionate and Resilient organs. Right, follow-up for heart failure (HF), all-cause mortality, myocardial infarction (MI) and atrial fibrillation (AF), with the patients scanned and followed (Supplementary Table 6). **b**, Pearson correlation with chronological age (CA) and mean absolute error (MAE) at each patient’s earliest valid scan. Global, the global TomoClock age refitted on the organs analyzed. **c**, Gain in cross-validated C-index when the global or organ-specific (organ in parentheses) TomoClock age gap was added to CA (open markers) or to CA and the CAC score (filled markers). **d**, Kaplan–Meier cumulative incidence curves (the proportion of patients with the outcome over time) by number of aged organs (of six, adipose tissue included). **e**, Hazard ratios (HRs) by number of aged organs relative to none, adjusted for CA; columns as in **d**. Numbers to the right of **c** and **e** give each estimate with its 95% CI. Error bars, 95% CIs.

We next evaluated whether TomoClock adds prognostic information in this cohort. Among the 21,565 patients with follow-up, adding the global TomoClock age gap to CA raised the C-index for heart failure from 0.710 to 0.734 (gain 0.024, 95% CI 0.013–0.034), for all-cause mortality from 0.762 to 0.787 (gain 0.026, 95% CI 0.004–0.046), for myocardial infarction from 0.670 to 0.695 (gain 0.025, 95% CI 0.003–0.047) and for atrial fibrillation from 0.685 to 0.700 (gain 0.015, 95% CI 0.006–0.025; Fig. 6c). We then asked whether this information extends beyond the CAC score, the most widely used CT measure of coronary risk, which guides preventive therapy in clinical practice [37, 38] and is the reason these scans were acquired. Added to CA and the CAC score, the global TomoClock age gap improved the C-index for heart failure from 0.714 to 0.733 (gain 0.019, 95% CI 0.010–0.027) and for atrial fibrillation from 0.688 to 0.701 (gain 0.013, 95% CI 0.005–0.022), and the aortic age gap improved it for heart failure to 0.731 (gain 0.017, 95% CI 0.008–0.025; Fig. 6c).

Risk also rose with the number of aged organs, counted among the six organs. Compared with patients without aged organs, those with five or more had a higher risk of heart failure (HR 2.59, 95% CI 1.86–3.61), myocardial infarction (HR 2.33, 95% CI 1.52–3.59), atrial fibrillation (HR 2.44, 95% CI 1.86–3.20) and all-cause mortality (HR 2.38, 95% CI 1.25–4.56; Fig. 6d,e). Each additional aged organ was associated with a 24% higher risk of death (HR 1.24, 95% CI 1.11–1.37).

Nearly half of these patients (9,672 of 21,565) had a CAC score of zero, which indicates low cardiovascular risk and leaves the CAC score unable to stratify them further [38]. Among them, each s.d. of the global TomoClock age gap was associated with a higher risk of heart failure (HR 1.46, 95% CI 1.22–1.75; 125 events) and myocardial infarction (HR 1.49, 95% CI 1.17–1.91; 62 events), similar to patients with a CAC score above zero (HR 1.44, 95% CI 1.30–1.60 and HR 1.38, 95% CI 1.20–1.60).

Patients with three or more aged organs had twice the risk of heart failure (HR 2.10, 95% CI 1.34–3.29) and myocardial infarction (HR 2.04, 95% CI 1.17–3.57) of those with none, and the global TomoClock age gap raised the C-index for heart failure from 0.672 to 0.701 (gain 0.029, 95% CI 0.005–0.053; Supplementary Table 7).

Together, these results show that TomoClock transfers from research cohorts to real-world clinical care: deployed at a large US hospital on cardiac CT, it outperformed the CAC score for heart failure (C-index 0.734 versus 0.714, each combined with CA), added prognostic value beyond the CAC score and identified patients at higher risk of heart failure, myocardial infarction, atrial fibrillation and death, turning each calcium scoring CT into an assessment of multi-organ aging.

## Discussion

In this study, we developed TomoClock, a multimodal organ age clock that estimates the biological age of ten organs from routine chest CT. Trained jointly on CT images and organ-specific radiology report sentences, TomoClock produced organ age estimates that correlated closely with CA, captured mutually independent aging across organs and tracked with radiological findings in the corresponding organ. In external evaluation on the NLST cohort, TomoClock provided prognostic value beyond 17 clinical risk factors: cause-specific mortality was best captured by the organ of origin, and all-cause mortality escalated in a burden-dependent manner with the number of aged organs, reaching a hazard ratio of 3.18 for seven or more aged organs compared with none. Across three annual screening CTs, organ age estimates remained stable within individuals, and a faster longitudinal aging rate was associated with mortality independently of the age gap at T0. Together, these findings establish routine chest CT as a source of organ-specific biological age that requires no additional examination. Beyond research cohorts, TomoClock transferred to real-world clinical care.

Deployed at a large US hospital, it was applied to 43,581 CT scans acquired for coronary artery calcium (CAC) scoring, which differ from the training CT in acquisition and anatomical coverage. Even on these partial-chest scans, TomoClock added prognostic value beyond the CAC score, the most widely used CT measure of coronary risk, raising the C-index for heart failure from 0.714 to 0.733. It remained informative among patients with a CAC score of zero, nearly half of the cohort, whom the CAC score cannot stratify further. The CAC score measures a single process, coronary atherosclerosis, whereas heart failure reflects the aging of the myocardium, the aorta and other organs that the same scan also images; by reading these organs, TomoClock captures risk that calcium burden alone misses, which may explain why its gain was largest for heart failure. Because it ran on scans that the hospital had already acquired, without new examinations or clinical data, this deployment indicates that organ age could be reported alongside the CAC score at scale.

In the present study, we found that TomoClock organ age reflects both organ-specific pathology and corresponding cause-specific mortality. Older-looking organs exhibited classic age-related structural changes, including coronary and aortic calcification, emphysema and degenerative changes in the vertebrae, while aortic and heart age gaps were most strongly associated with cardiovascular mortality, and lung and liver age gaps with respiratory mortality. These associations align with the established prognostic value of CT-detected vascular calcification [25, 26] and emphysema [28, 29], and parallel the organ-specific disease links reported for proteomic clocks, such as heart aging with heart failure and lung aging with chronic obstructive pulmonary disease [9, 10]. Unlike blood-based clocks, which assign protein signatures to organs through their tissue of origin, and MRI clocks, which summarize each organ by a fixed set of measurements [18], TomoClock learns from the full three-dimensional image of each organ, so that structural changes such as calcification, emphysema and bone degeneration enter its estimates. Notably, the rib age gap was associated with both all-cause and lung-cancer mortality, although the ribs are rarely the focus of chest CT reading, indicating that routine chest CT holds prognostic signals beyond the organs it is usually acquired to examine. Aligning each organ with the report sentences that describe it places images and radiological language in a shared space, in which the findings most closely associated with an older-looking organ can be retrieved directly and each organ representation matches the report of its own scan, making organ age interpretable in the terms radiologists use. Mortality escalated with the number of aged organs, and longitudinal organ aging rates added prognostic value beyond a single baseline measurement, echoing findings from longitudinal analyses of other biological aging metrics [20, 21].

These findings point to several clinical settings in which TomoClock could be deployed. In lung-cancer screening, low-dose CT is performed annually in individuals at high risk of cardiovascular and respiratory disease. Indeed, in NLST, cardiovascular and respiratory deaths combined outnumbered lung-cancer deaths (1,377 versus 801). TomoClock operates directly on the images already acquired by screening programs without requiring clinical history, enabling identification of participants with multiple aged organs or rapid aging rates who may benefit from targeted cardiovascular and respiratory prevention alongside screening. Moreover, because screening is longitudinal, each annual round can dynamically update individual organ ages and aging rates. Given that TomoClock was trained on routine diagnostic CT and validated on low-dose screening CT and on calcium scoring CT in routine hospital care, it is readily applicable to the many types of chest CT acquired in real-world care. Future prospective studies could test whether clinical interventions guided by organ age and aging rates prevent incident disease.

We note several considerations and limitations to inform future work. First, NLST enrolled predominantly White current and former heavy smokers aged 55–74 years, whereas CT-RATE and our hospital cohort each derived from a single institution, and the hospital cohort had a median follow-up of 3.1 years, with outcomes from institutional records. Multi-center external validation in routine diagnostic CT across more diverse populations, with comprehensive capture of incident cardiovascular, metabolic and mortality outcomes, will therefore be essential. Second, chest CT captures only part of the liver, spleen, kidneys and pancreas, which likely explains the lower accuracy of these organ clocks; extending TomoClock to combined chest–abdomen CT would enable full-organ assessment. Finally, aging rates were estimated across three annual scans over two years; longer longitudinal follow-up will be valuable to characterize how organ aging trajectories evolve over extended periods and to identify their modifiable drivers. In summary, every chest CT acquired in routine care already records how each organ is aging, and TomoClock can read this record. By learning from images and the radiology reports that describe them, it makes organ age a by-product of everyday imaging, opening the way to organ-targeted prevention at population scale.

## Methods

### Study design and cohorts

We developed TomoClock, ten multimodal organ age clocks, on diagnostic chest CT with radiology reports and evaluated it in an external screening cohort. The development cohort was CT-RATE [35], a public collection of non-contrast chest CT scans with radiology reports from a single institution in Istanbul, Turkey. Its published partition comprises 47,149 training volumes from 20,000 patients and 3,039 volumes from 1,304 other patients, which we used as the test set. We excluded volumes without a recorded age (12 training and 2 test volumes) and volumes without CT and organ masks on the processed grid (793 and 39), leaving 46,344 training volumes (24,117 examinations, 19,990 patients) and 2,998 test volumes (1,562 examinations, 1,303 patients), acquired between January 2016 and November 2022. We randomly assigned 10% of the training patients, with all their volumes, to a validation set used to select checkpoints and fit the global TomoClock age, leaving 41,711 training volumes (21,708 examinations, 17,991 patients) and 4,633 validation volumes (2,409 examinations, 1,999 patients). Age and sex were taken from the DICOM metadata released with CT-RATE. Training patients were aged 1.6 to 102 years (42.5% women), validation patients 1.5 to 102 years (41.8% women) and test patients 18 to 96 years (44.4% women).

The external cohort was the CT arm of the National Lung Screening Trial (NLST) [24, 36], which enrolled current and former smokers aged 55–74 years with at least 30 pack-years at 33 US centers between August 2002 and April 2004 (ClinicalTrials.gov NCT00047385) and offered three annual low-dose CT examinations (T0, T1 and T2). TomoClock was applied to 72,655 NLST scans from 26,239 participants, obtained from The Cancer Imaging Archive [43, 44]. Screening rounds were assigned from the DICOM headers and the screening records, which identified 25,806 participants with a T0 scan. Of these participants, 25,682 were linked to the outcome and covariate files, 19,557 had valid estimates for all ten organs and 18,989 had complete clinical covariates and positive follow-up. These 18,989 participants formed the prognostic cohort. Age at randomization and sex were taken from the NLST participant file. Participants of the prognostic cohort were aged 55 to 74 years (40.7% women). Participant characteristics are given in Extended Data Table 1.

Follow-up started at the T0 CT, computed as the NLST exit or event day minus scr_days0, and used the 2015 extended mortality follow-up. All-cause mortality used the recorded death day. Cause-specific outcomes were lung-cancer mortality (adjudicated, finaldeathlc_2015), cardiovascular (ICD-10 chapter I), respiratory (J), digestive (K), endocrine, nutritional and metabolic (E), external-cause (V–Y) and other-cancer mortality (C, excluding C34), with deaths from other causes censored. Lung-cancer incidence used the NLST lung-cancer dataset, with time to diagnosis for cases and cancer-free follow-up for others (median 6.6 years). These nine outcomes were analyzed in every analysis with more than one outcome.

The clinical model contained 17 risk factors from the baseline questionnaire: CA, sex, current smoking, pack-years, cigarettes per day, smoking duration, years since quitting (zero for current smokers), body mass index, race (White, Black, other), education (seven ordered levels, with an indicator for other), COPD or emphysema, diabetes, hypertension, heart disease, stroke, any prior cancer and lung cancer in a first-degree relative. These cover the PLCOm2012 predictors [41]. Continuous covariates and gaps were standardized in the prognostic cohort.

Participants with a missing clinical risk factor were excluded (568 of the 19,557 with valid estimates for all ten organs; Supplementary Table 1), and no missing values were imputed.

The NLST was approved by the institutional review board of each participating center, and its participants gave written informed consent [24]. CT-RATE and NLST data are de-identified and were used under their data-use agreements. NLST clinical data were obtained through the National Cancer Institute Cancer Data Access System under project NLST-1359. The analyses of CT-RATE and NLST used only de-identified data and involved no contact with participants. The analysis of the hospital cohort was conducted under two protocols approved by the Institutional Review Board of Houston Methodist, PRO00037760 (Multi-Modal AI to Predict Cardiovascular Risk), which covers the analysis of the images together with clinical data, and PRO00025790 (Cardiovascular Disease Health System Registry), which covers the registry that provides the diagnoses and the outcomes. Both are retrospective reviews of records collected in routine care, for which the review board waived informed consent and HIPAA authorization. The hospital cohort was restricted to examinations on or after 22 May 2016, the first date covered by the imaging protocol, and to patients aged 18 years or older at the examination, as both protocols specify.

### Data preprocessing

Organ masks followed the TotalSegmentator v2 label schema [40]. The ten targets comprised the heart, the five lung lobes, the aorta, vertebrae T3–T12, ribs 3–12 bilaterally, the liver, the spleen, both kidneys (including renal cysts), the pancreas and adipose tissue, defined as the union of the subcutaneous, torso and intermuscular fat labels from the TotalSegmentator tissue-type model, excluding skeletal muscle. CT volumes were resampled to 2-mm isotropic voxels using trilinear interpolation, and masks were resampled onto the same grid using nearest-neighbor interpolation. Image intensities were clipped to [−1,000, 1,000] Hounsfield units (HU) and linearly scaled to [0, 1], and volumes were center-cropped or padded to 256 × 256 × 256 voxels.

Each organ crop was centered on the corresponding mask bounding box. At 2-mm isotropic spacing, crop dimensions were 96 × 96 × 96 voxels for the heart, 192 × 64 × 96 for the aorta and thoracic vertebrae, 96 × 96 × 128 for the spleen, 96 × 160 × 96 for the kidneys and 96 × 128 × 96 for the pancreas. Crops for the lungs, ribs and liver measured 128 × 128 × 96 voxels at 2.75-, 3.0- and 2.67-mm spacing, respectively, whereas the adipose crop measured 128 × 128 × 128 voxels at 3.56-mm spacing, covering the full 512-mm field of view. Within each crop, voxels outside the mask dilated by three voxels were set to zero so that each clock attended exclusively to its target organ, while the undilated mask guided the attention readout. An organ estimate was deemed valid if the mask was present and remained non-empty after eightfold downsampling, and, for adipose tissue, contained at least 1,000 voxels (8 ml). For the spleen, kidneys and pancreas, which are only partially captured on chest CT, validity additionally required that every crop position within the *±*8-voxel training jitter retained at least 95% of the native mask volume.

Qwen3.8-27B [45] was used to extract organ-specific report sentences from the Findings_EN section of each CT-RATE report, preserving original wording and negations while splitting multi-organ statements into separate clauses. For each report, the model also classified each organ as abnormal (at least one pathological finding, including calcifications, nodules, cysts, degenerative changes, atrophy or fractures), normal (described solely as normal or with negated findings) or not mentioned. Pancreas report sentences were filtered using stricter rules, yielding valid sentences for 564 training scans (1.4%). Adipose report sentences were selected from the same extracted clauses using keywords (fat, fatty, adipose, lipoma, obesity), excluding references to the liver, gallbladder or medical devices, and were labeled abnormal when describing features such as lipoma, hernia, fat stranding or increased attenuation; this yielded report sentences for 1,269 of 21,708 training examinations (5.8%). A frozen CXR-BERT-specialized encoder [46] embedded each report sentence using mean pooling over tokens (truncated at 64 tokens). For each organ, unique report sentences formed its text vocabulary, and the sentences assigned to a given scan served as its positive targets. Reports were used exclusively during training, whereas inference relies solely on the CT volume and organ masks.

### TomoClock architecture and multimodal training

Each organ had its own clock, consisting of a three-dimensional Swin Transformer encoder [47, 48] initialized from the MONAI self-supervised Swin checkpoint [49], a mask-guided multiscale readout and an age-regression head. At each of the four encoder scales, features within the organ mask were pooled into spatial bins, and a learned organ query attended to the bins of all scales through cross-attention to give the organ representation. A projection head mapped this representation to an embedding that the contrastive loss aligned with the report sentences, and the age head mapped the aligned representation to the predicted age. Supplementary Table 5 lists the architecture and training settings.

The training loss was *L* = *L*_age_ + *L*_text_. *L*_age_ was the Smooth-L1 loss (transition 1 year) between predicted age and CA. *L*_text_ was a multi-positive InfoNCE loss [50],

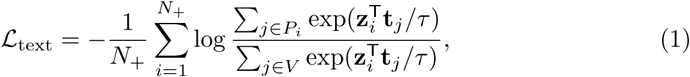

where **z***_i_* and **t***_j_* are L2-normalized image and projected sentence embeddings, *P_i_* the positive targets of scan *i*, *V* the organ vocabulary, *N*_+_ the number of scans in the batch with at least one positive sentence and *τ* = 0.1. Scans without report sentences contributed to *L*_age_ only.

Each clock was trained for 20 epochs with AdamW [51] and random translations of up to *±*8 voxels per axis, and the checkpoint with the lowest MAE on the validation set was selected. To assess the contribution of the report loss, we retrained each clock without it, with the same data, crops, initialization, augmentation, seed and checkpoint selection (Extended Data Fig. 7). Inference used centered crops.

### Organ-specific age gaps and aged organs

The organ age gap was the difference between the predicted organ age and CA, corrected for the age bias common to age clocks [52] by subtracting its linear regression on CA. The regression was fitted within each cohort, in the CT-RATE test set and in the NLST T0 scans, and the NLST coefficients were also applied at T1 and T2 (Supplementary Table 2 and Extended Data Fig. 1d).

The global TomoClock age was a weighted sum of the ten organ ages, with weights fitted by least-squares regression of CA on the organ ages in the validation set (4,250 volumes with all ten organs; Supplementary Table 2) and then applied to the test set and NLST. Its age gap, the global TomoClock age gap, was corrected in the same way.

Organs with an age gap above +5 years were classified as Accelerated (aged), those below −5 years as Resilient and the rest as Proportionate, and the number of aged organs measured each individual’s aging burden.

### Age estimation and radiological findings

Agreement between predicted organ age and CA was evaluated using MAE and Pearson’s correlation coefficient for each organ across all valid CT-RATE test scans and NLST T0 scans. Inter-organ correlations between organ age gaps were computed among CT-RATE test volumes with valid estimates for all ten organs and within the NLST prognostic cohort.

We used 16 binary abnormality labels extracted from the radiology reports by the CT-RATE authors [35]. Each radiological finding was regressed individually against each organ age gap and CA using logistic regression with standard errors clustered at the patient level. In a second model, the ten organ age gaps were entered together, in the 2,747 volumes with estimates for every organ, to ask whether each finding remained associated with its own organ after accounting for the other nine. Because each analysis covered 160 organ–finding pairs (ten organs by 16 findings), *P* values were corrected for multiple comparisons with the Benjamini–Hochberg procedure. Thirteen findings were matched to their organ of origin (Extended Data Fig. 2), and the four cardiovascular findings alongside emphysema were examined in detail. Discriminative performance was quantified by the AUROC of logistic regression models incorporating CA, with or without an individual organ age gap or the global TomoClock age gap, evaluated via patient-grouped tenfold cross-validation.

Text–image alignment analyses were conducted on the CT-RATE test set using cosine similarity between image and report sentence embeddings from the contrastive objective. For cross-modal retrieval, unique test-set report sentences for a given organ were ranked by similarity to each scan volume, and recall at 1 and 10 was defined as the proportion of volumes whose own report sentence appeared within the top 1 and top 10 ranks, benchmarked against random ranking. Training report sentences were labeled abnormal or normal if they appeared exclusively in reports with that corresponding organ status. Associations between the organ age gap and an abnormal organ description were estimated via logistic regression adjusted for CA. For every training report sentence occurring in at least 20 reports, we calculated the partial correlation between its image similarity and the organ age gap, adjusting for CA. Fig. 2e displays, for each organ, the two abnormal report sentences with the highest positive partial correlations and the non-abnormal report sentence with the lowest correlation, among sentences naming the organ.

To evaluate the contribution of report supervision, each organ clock was retrained using the age loss alone. The two model versions were compared across CT-RATE test-set MAE, AUROC for the 13 organ-matched findings, correlation between their respective organ age gaps in the CT-RATE test set and NLST T0, and the gain in C-index for the global and organ-specific age gaps in NLST using the exact cross-validation folds of the prognostic analysis. The global TomoClock age for the retrained clocks was refitted following the same procedure described above.

### Prognostic analyses

Associations with mortality and lung-cancer incidence were estimated using Cox proportional hazards models [53] adjusted for CA, evaluating one organ age gap per model. *P* values were adjusted for multiple testing across all 90 organ–outcome pairs (ten organs across nine outcomes) using the Benjamini–Hochberg procedure. Survival curves were estimated via the Kaplan–Meier method [54] and compared using the log-rank test.

Discriminative performance was quantified by Harrell’s C-index [55] using tenfold cross-validation [56]. All models were evaluated across the same ten folds: each model was fitted on nine folds and applied to the held-out fold, and both the C-index and the difference in C-index between models (Δ*C*) were computed from the pooled out-of-fold predictions.

The TomoClock (global) model added the global TomoClock age gap, and the TomoClock (organ-specific) model added the age gap of a single organ, to either CA alone or the clinical model. For each outcome, the organ-specific model selected the organ whose age gap achieved the highest C-index when combined with CA (Fig. 3a), and Extended Data Fig. 4 reports results for every individual organ. Supplementary Tables 3 and 4 provide the fitted clinical models incorporating the global TomoClock age gap.

Participants were stratified by the number of aged organs (0, 1–2, 3–4, 5–6 and 7–10). Cumulative mortality was estimated using the Kaplan–Meier method, and HRs, both relative to participants with zero aged organs and per additional aged organ, were estimated from Cox models adjusted for CA. Mortality rates were also tabulated across each specific combination of aged organs.

### Longitudinal analysis

The longitudinal cohort comprised the 12,182 participants of the prognostic cohort with T0, T1 and T2 scans and valid estimates for all ten organs at every visit. Age at each NLST scan was the age at randomization plus 0, 1 or 2 years at T0, T1 and T2. Within-person stability was the Pearson correlation between visits of each gap, of the number of aged organs and of the global TomoClock age gap. The aging rate of each organ was the yearly change in its age gap, fitted by least squares across the three CTs, and the global aging rate was computed in the same way from the global TomoClock age gap. The annual increase in each organ’s estimated age was one plus its mean aging rate. Aged organs at T1 and T2 were defined with the thresholds used at T0, and Supplementary Fig. 1 describes the organ-level R/P/A sequences across the three visits.

For the landmark analysis, follow-up restarted at the date of the T2 CT among the 12,181 participants who remained alive and under follow-up at that time. Outcomes were modeled using Cox proportional hazards regression adjusted for CA, the age gap at T0 and the standardized aging rate of either a single organ or the global TomoClock age gap. The aging-rate analyses evaluated all nine clinical outcomes, censoring deaths from other causes for cause-specific mortality and restricting lung-cancer incidence analyses to participants free of lung cancer at the T2 CT. The false discovery rate was controlled across all 99 estimates (ten organs and the global TomoClock age gap across nine outcomes). To compare the slowest and fastest aging-rate quartiles, participants in these two extreme quartiles were entered into a Cox model containing a binary indicator for the fastest quartile alongside CA and the age gap at T0; adjusted survival curves were derived by averaging model-predicted survival across all included participants with the quartile indicator counterfactually set to each group in turn, with 95% CIs estimated from 200 participant-level bootstrap resamples. For the global TomoClock age gap, participants were additionally stratified into tertiles of the age gap at T0 (older-looking, typical and younger-looking) and tertiles of the aging rate, and all nine resulting joint subgroups were entered into a single Cox model adjusted for CA, using the middle tertile for both metrics as the reference group.

### Saliency maps

Saliency maps were computed with integrated gradients [42] for the heart, lungs, aorta, thoracic vertebrae and ribs, the five organs fully covered by chest CT, for which the attributions accounted for the predicted age with a median error of 0.6% to 4.4% in the CT-RATE test set. The analysis included 24 NLST participants per organ with valid estimates on all three CTs: 12 with the fastest aging rate (top 5%) and 12 with a typical aging rate, matched on sex, scanner manufacturer, CA and age gap at T0.

Each pair of scans from the same participant was aligned by image registration, and their saliency maps were compared by Pearson correlation and by the overlap of their 10% most salient voxels. These within-participant comparisons, covering all 24 participants per organ, were compared with pairs of scans from different participants using the Wilcoxon signed-rank test (Extended Data Fig. 6b,c). Fig. 5 shows, for each organ, the participant with the highest correlation between saliency maps across the three CTs.

### Hospital cohort

We applied TomoClock on site to non-contrast CT scans acquired for coronary artery calcium (CAC) scoring and reconstructed with a soft-tissue kernel at Houston Methodist (Houston, Texas, USA) between 22 May 2016 and 2026 in patients aged 18 years or older at the examination (43,581 scans of 41,409 patients), using the same preprocessing and model weights as in NLST; only aggregate results left the hospital. The scan field covered a median craniocaudal length of 135 mm: the heart was truncated by the field in 84% of valid estimates and the remaining organs in nearly all, whereas the kidneys and pancreas lay mostly outside the field and the liver and spleen were only partly imaged; these four organs were excluded. The global TomoClock age was refitted on the remaining six organ clocks in the validation set.

Outcomes were ascertained from the hospital’s CAC registry, linked to its cardiovascular disease registry and electronic health record. For each patient, we selected the earliest registry-linked CT with complete data for CA, sex, CAC score and all six organ age gaps. Follow-up started 30 days after the CT and continued until the first event or data cutoff; patients without subsequent encounters after this landmark, or with events prior to it, were excluded. Endpoints were heart failure, all-cause mortality, myocardial infarction and atrial fibrillation, with dates of death obtained solely from hospital records.

Statistical analyses followed those in NLST (Statistical analysis), including cohort-specific age correction of organ age gaps, counting aged organs across the six available organs and defining TomoClock (organ-specific) identically. Models were adjusted for CA and sex, with log(CAC + 1) added when adjusting for the CAC score. In a subgroup analysis, patients were divided into those with a CAC score of zero and those with a CAC score above zero. Organ age gaps, their s.d. and the definition of aged organs were those of the whole cohort; aged organs were grouped as none, one or two, and three or more; and models were fitted for outcomes with at least 30 events in the subgroup.

### Statistical analysis

All models included sex as a covariate. Unless stated otherwise, regression models were adjusted for CA, with ORs and HRs reported per s.d. increase in the organ age gap alongside Wald 95% CIs. Cox proportional hazards models handled tied event times using Efron’s approximation and included an *L*_2_ (ridge) penalty of 0.001. Ninety-five percent CIs for MAE, AUROC and C-index, as well as for differences between models, were derived via patient- or participant-level bootstrap resampling, with improvements considered statistically significant when the 95% CI excluded zero. All statistical tests were two-sided. *P* values adjusted for multiple testing using the Benjamini–Hochberg procedure [57] are reported as *q* values, with statistical significance defined at *q <* 0.05. In radar plots, each spoke runs from the highest value across models (outer ring) to that value minus 1.1 times the range across models (inner ring). All analyses were performed in Python 3.11.15 using NumPy 2.4.4, pandas 2.3.3, SciPy 1.17.1, statsmodels 0.14.6 [58], scikit-learn 1.8.0 [59], lifelines 0.30.3 [60], SimpleITK 2.5.5, PyTorch 2.6.0 and MONAI 1.5.2.

## Use of large language models

Qwen3.8-27B extracted report sentences and organ status from radiology reports for training supervision and the text–image alignment analyses, as described above. Anthropic Claude assisted with analysis code, figure preparation and manuscript editing.

## Reporting summary

Further information on research design is available in the Nature Portfolio Reporting Summary linked to this article.

## Data availability

CT-RATE images, reports and abnormality labels are publicly available under the dataset’s terms of use [35]. NLST CT images are publicly available from The Cancer Imaging Archive [43], and NLST clinical data are available to approved investigators through the National Cancer Institute Cancer Data Access System (https://cdas.cancer.gov/nlst/). TotalSegmentator masks, organ age predictions and organ age gaps derived from NLST are participant-level data covered by the NLST data-use agreement and are available on request to the corresponding authors for investigators with NLST approval. Data from the hospital cohort are not publicly available because they contain protected health information, and only aggregate statistics left the hospital; requests may be addressed to the corresponding authors and require approval by the institution. Source Data for Figs. 2–6 and Extended Data Figs. 1–7 are provided with this paper.

## Code availability

Code for training and applying TomoClock and for the analyses in this paper, together with the trained weights of the ten organ clocks, will be made publicly available upon publication. Software versions are given in Methods.

## Acknowledgments

We thank the participants and investigators who contributed to CT-RATE and the National Lung Screening Trial. The authors thank the National Cancer Institute for access to NCI’s data collected by the National Lung Screening Trial (NLST). The statements contained herein are solely those of the authors and do not represent or imply concurrence or endorsement by NCI. Figs. 1 and 6, Extended Data Figs. 1–7 and Supplementary Fig. 1 were partially created in BioRender. Li, A. (2026) https://BioRender.com/i5pnn4y.

## Author contributions

A.L. processed the data, performed the experiments and wrote the manuscript. Z.G. processed the data and performed the experiments. J.Q. and K.G. wrote the manuscript. M.A., B.B. and K.N. prepared the clinical data of the hospital cohort. H.X. advised on the study and revised the manuscript. S.A.-K. and W.Q. conceived and supervised the study.

## Competing interests

S.A.-K. reports serving on an advisory board for Mineralys and as a consultant for HeartFlow, and research funding from the National Institutes of Health (R01HL173186, R01HL184157 and R01HL189500). K.N. reports serving on advisory boards for Novartis, Amgen, Novo Nordisk and Esperion and as a consultant for Corsera Health, and research funding from the National Institutes of Health, the Patient-Centered Outcomes Research Institute, the American Heart Association, Esperion, Novartis and Ionis. The other authors declare no competing interests.

## Additional information

Supplementary Information is available for this paper. Correspondence and requests for materials should be addressed to Sadeer Al-Kindi or Wei Qiu.

---

**Extended Data Fig. 1.**
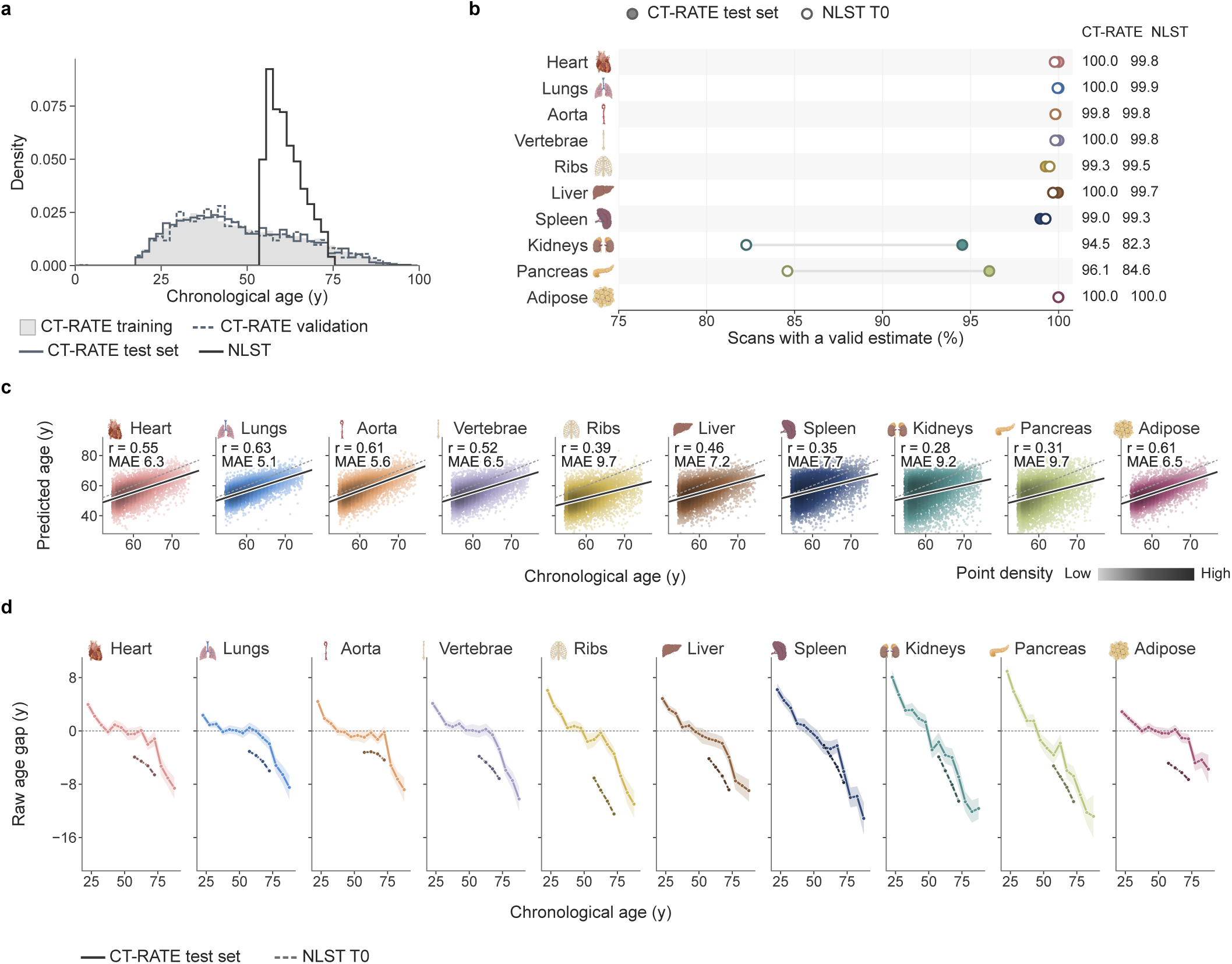
Organ-level age estimation in CT-RATE and NLST. **a**, Chronological age (CA) in CT-RATE training (17,991 patients), validation (1,999 patients) and test (1,303 patients), at the first volume of each patient, and in the NLST prognostic cohort at T0 (18,989 participants), in 2-year bins. **b**, Proportion of scans with a valid estimate for each organ in the CT-RATE test set (2,998 volumes, filled circles and left column of numbers) and at NLST T0 (25,806 participants, open circles and right column). **c**, Predicted age against CA at NLST T0 (21,226–25,802 participants per organ), with 4,000 randomly selected participants per organ shown. Numbers give the Pearson correlation and the mean absolute error (MAE). Points are colored by local density, the solid line is a least-squares fit to all participants and the dashed line identity, with integer ages jittered by up to *±*0.5 years. **d**, Mean predicted age minus CA by 5-year band of CA in the CT-RATE test set (solid) and at NLST T0 (dashed), with 95% CIs as bands. Age bands with fewer than 20 scans are not shown.

**Extended Data Fig. 2.**
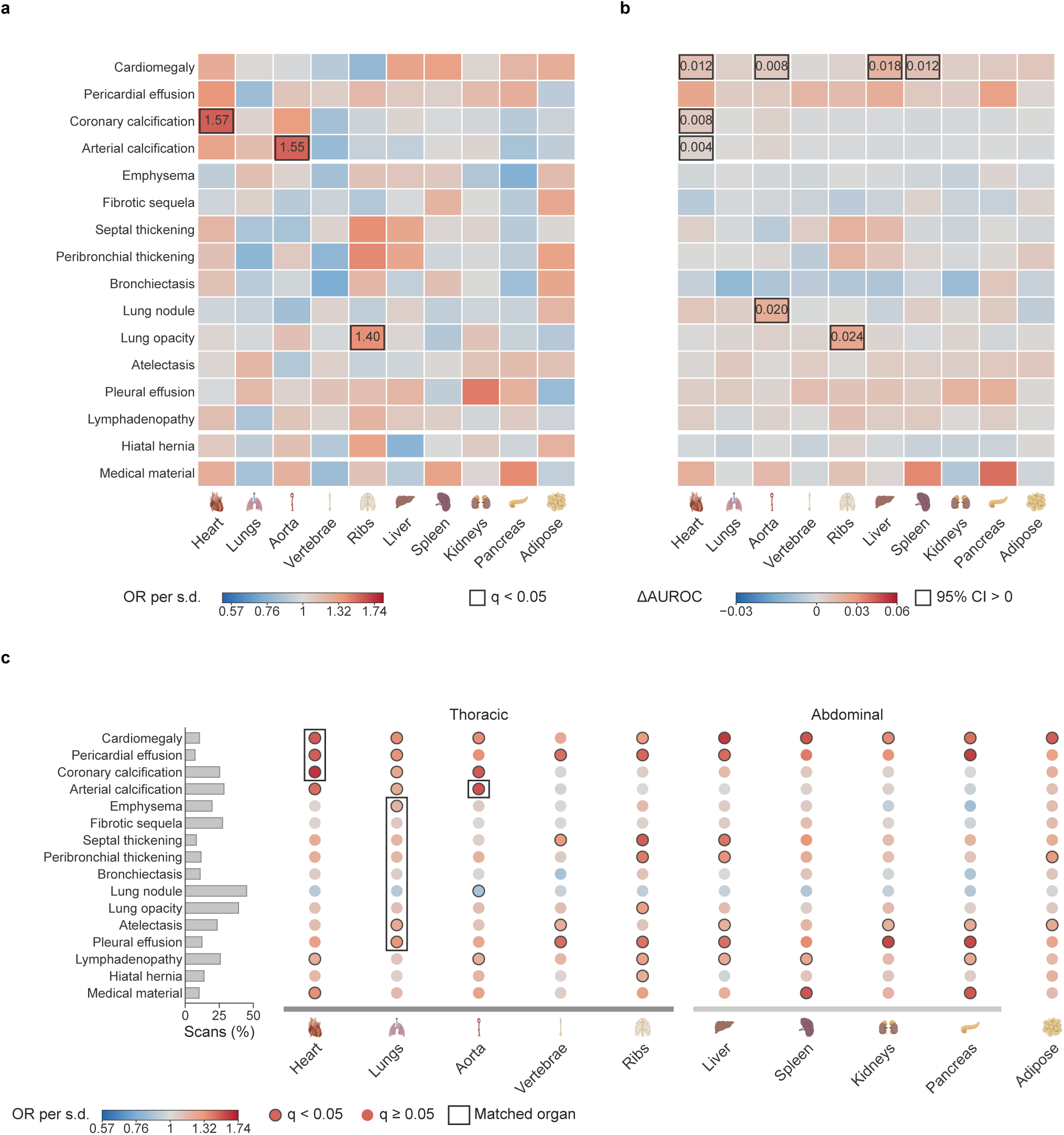
Organ–finding associations across all organs and findings. CT-RATE test set. **a**, Odds ratios (ORs) per standard deviation (s.d.) of each organ age gap from one logistic model per finding that includes all ten gaps and chronological age (CA), in the 2,747 volumes with valid estimates for all ten organs, with standard errors clustered by patient. Outlines mark Benjamini–Hochberg *q <* 0.05 across the 160 estimates, with the OR given in these cells. **b**, Gain in area under the receiver operating characteristic curve (AUROC) over CA from adding one organ age gap, by patient-grouped tenfold cross-validation in all volumes with a valid estimate for that organ. Outlines mark a patient bootstrap 95% CI above zero, with the gain given in these cells. Rows are ordered as in **c**. **c**, Associations of each organ age gap with the 16 CT-RATE findings from logistic models adjusted for CA, with standard errors clustered by patient (2,998 volumes). Fill shows the OR per s.d. and a dark outline Benjamini–Hochberg *q <* 0.05 across the 160 tests. Boxes mark the matched organ, and bars give prevalence.

**Extended Data Fig. 3.**
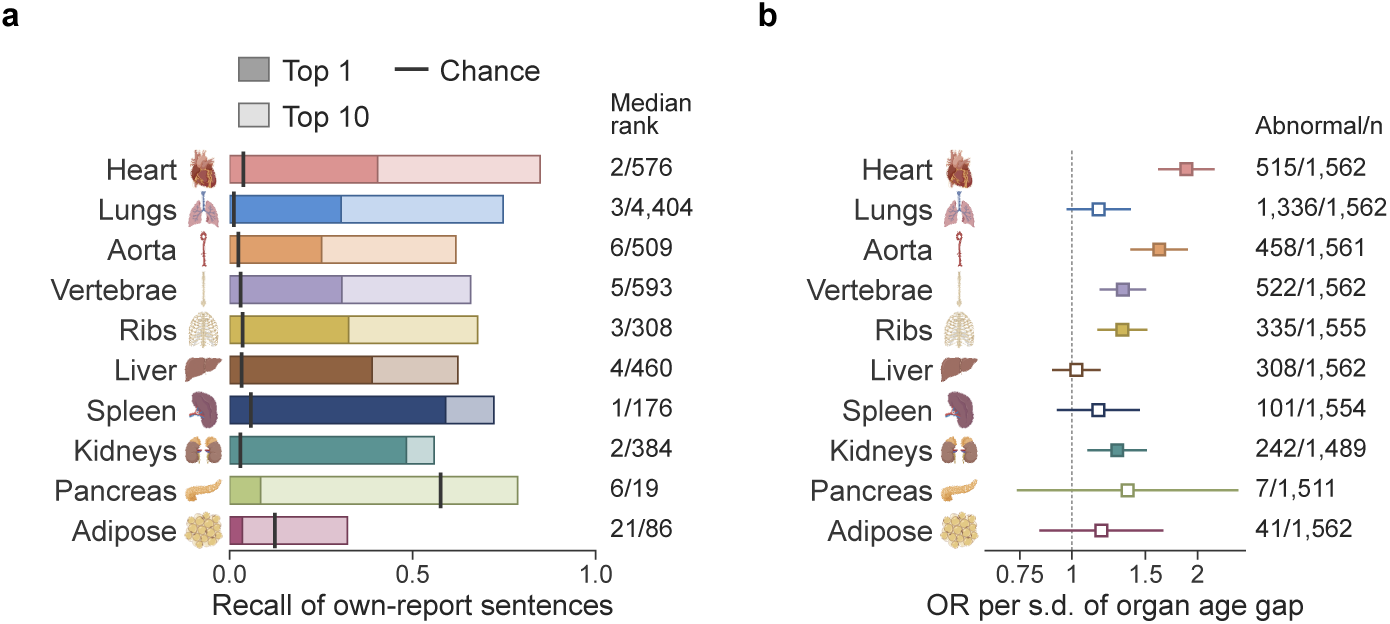
Alignment of organ representations with radiology report text. CT-RATE test set. **a**, Similarities between image and sentence embeddings in the space of the contrastive loss (Methods). Proportion of volumes for which a sentence from the volume’s own report ranked first (dark) or in the top ten (light) among the organ’s test-set sentences, with the chance proportion for the top ten (black line), in volumes with at least one sentence for the organ. Numbers give the median rank and the number of sentences. **b**, Odds ratios (ORs) per standard deviation (s.d.) of the organ age gap for an abnormal description of the organ, against a normal description or none, adjusted for chronological age (CA) (1,489 to 1,562 examinations of 1,256 to 1,303 patients). Filled squares, 95% CI excluding 1. Error bars, 95% CIs with cluster-robust standard errors by patient. Numbers give abnormal descriptions/examinations.

**Extended Data Fig. 4.**
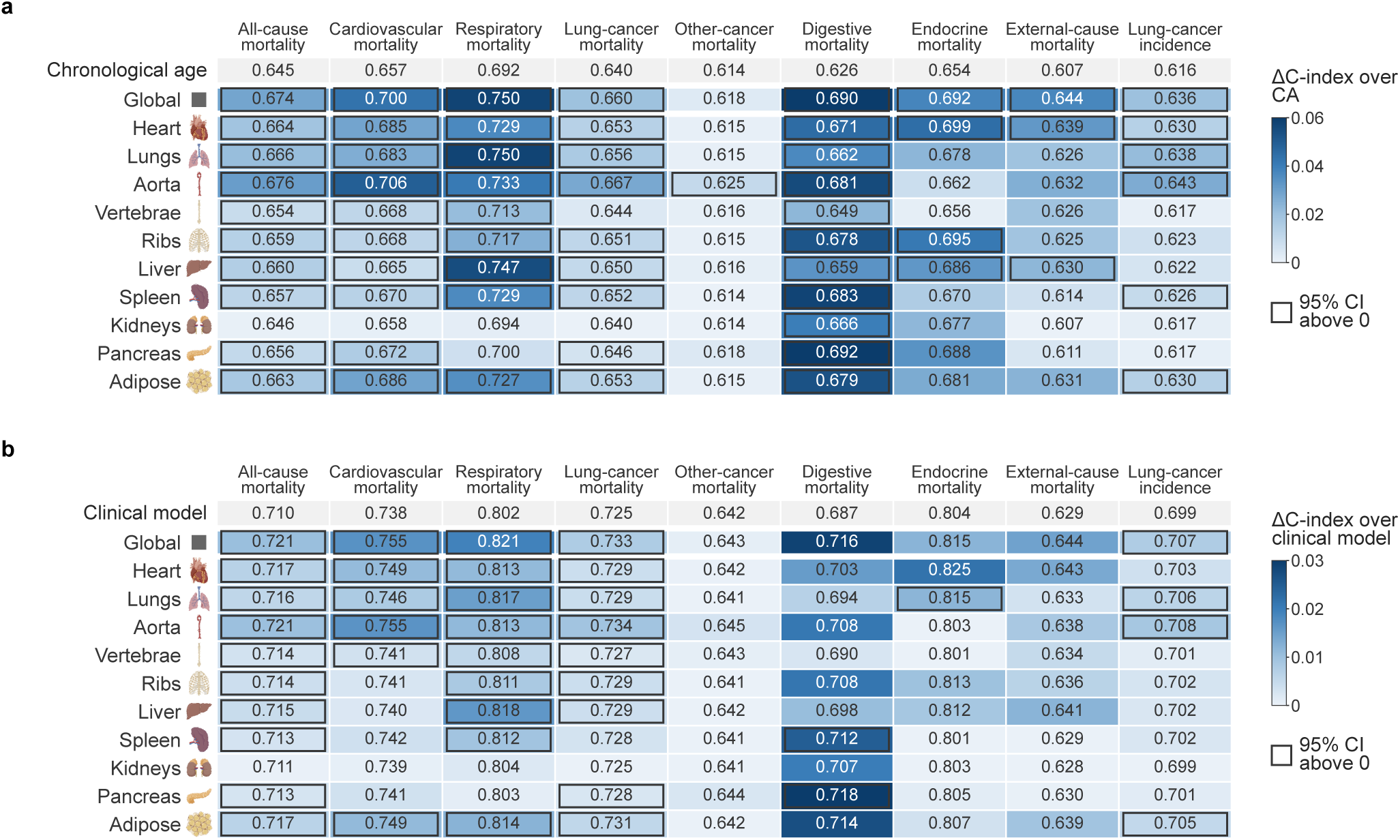
Discrimination of single organ age gaps. NLST, 18,989 participants, with the folds and bootstrap resamples of Fig. 3a. Each cell gives the tenfold cross-validated C-index of a Cox model, its fill the gain over the base model in the top row and a dark outline a participant bootstrap 95% CI of the gain above zero. **a**, Chronological age (CA) with the global TomoClock age gap or the gap of one organ. **b**, The clinical model with the global TomoClock age gap or the gap of one organ.

**Extended Data Fig. 5.**
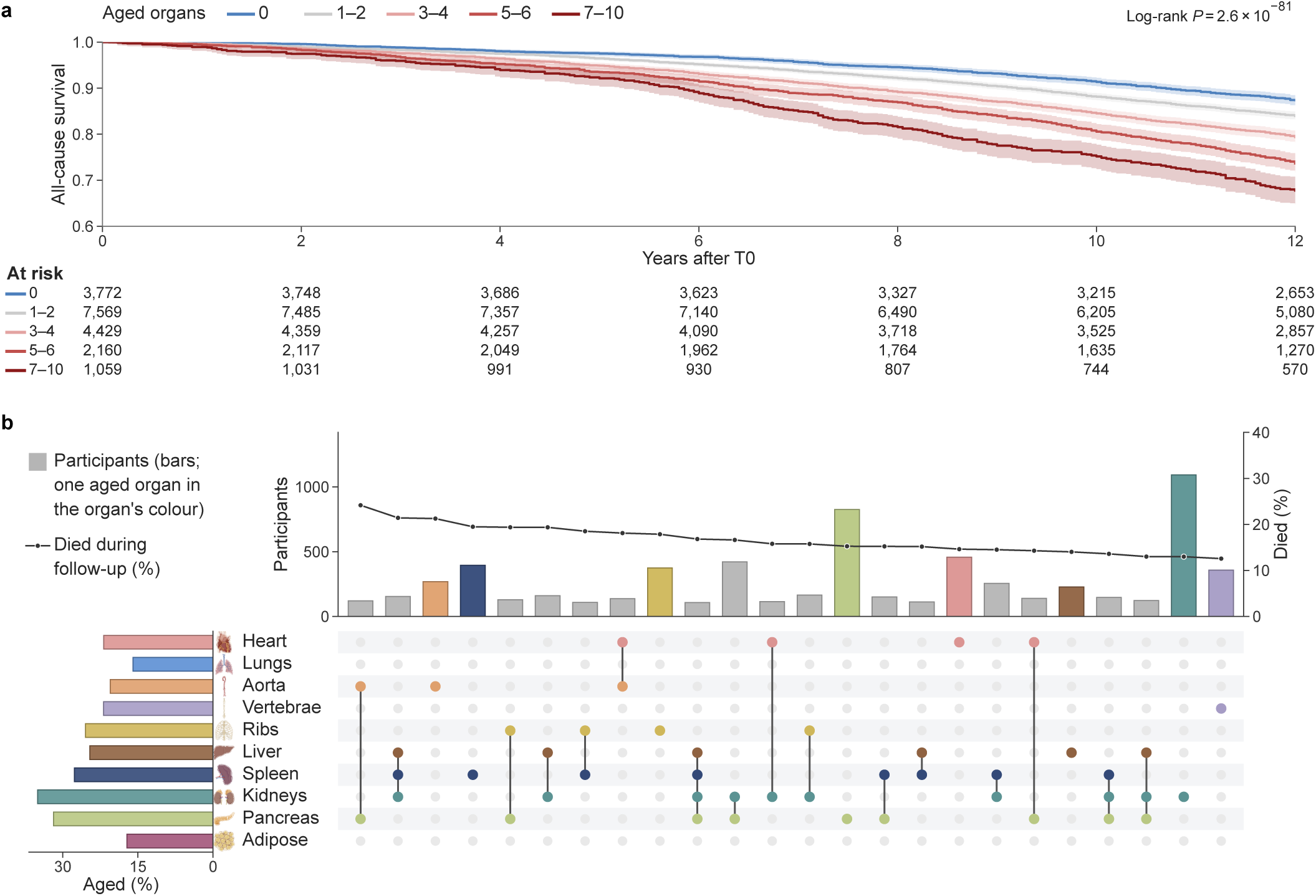
Survival and combinations of aged organs. NLST, 18,989 participants. **a**, Kaplan–Meier all-cause survival by number of aged organs, with 95% CIs and numbers at risk, in the colors of Fig. 3d,e. *P*, log-rank test across the five groups. **b**, The 24 most frequent combinations of aged organs, ordered by mortality (line), with participants (bars) and the proportion of participants in whom each organ was aged (left).

**Extended Data Fig. 6.**
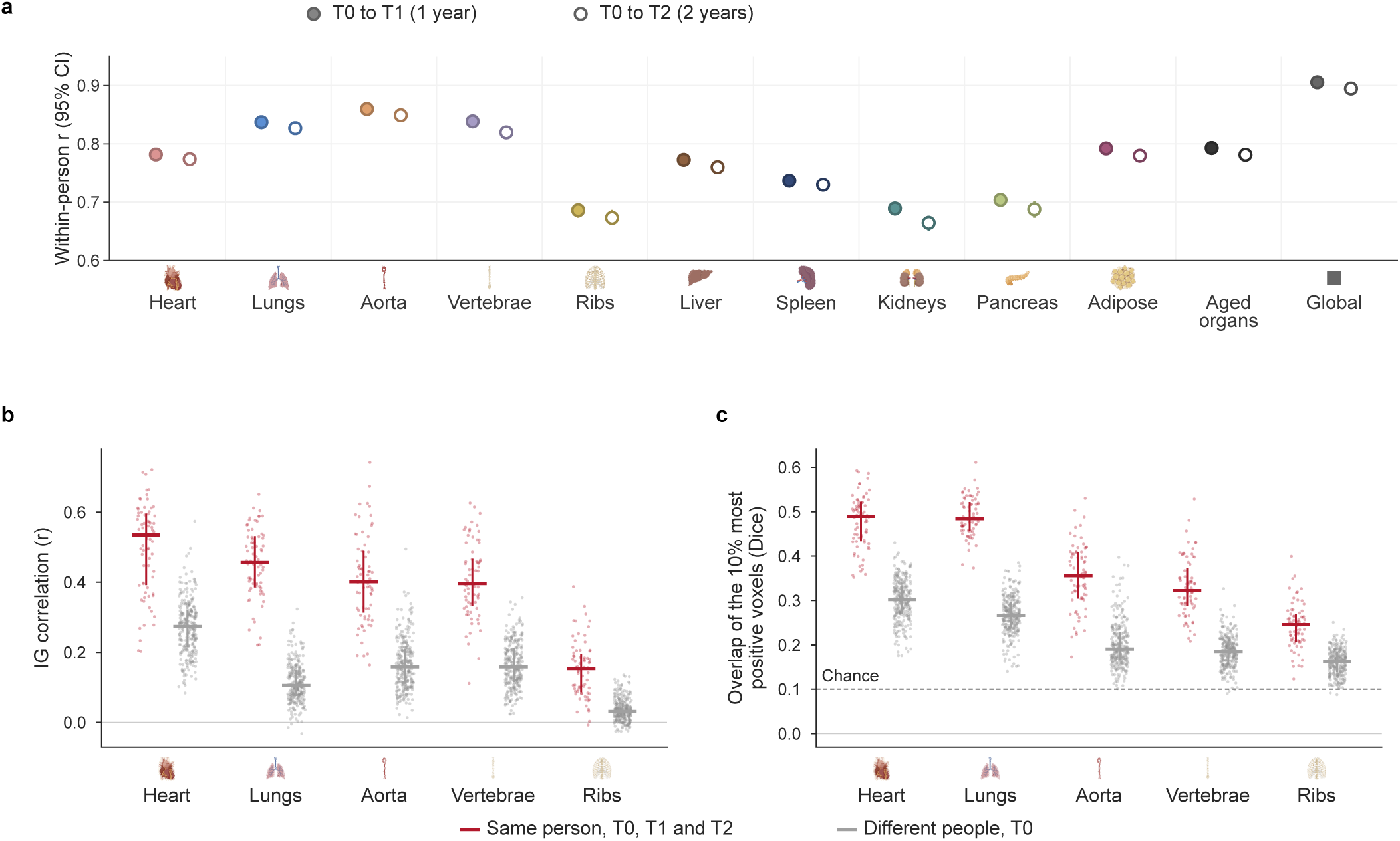
Consistency across three screening CTs. NLST. **a**, Within-person correlation of organ age gaps, of the number of aged organs and of the global TomoClock age gap between T0 and T1 (1 year) and between T0 and T2 (2 years), in the 12,182 participants with valid estimates for all ten organs at T0, T1 and T2. Filled circles, T0 to T1. Open circles, T0 to T2. Vertical lines, participant bootstrap 95% CIs. **b**,**c**, Saliency maps, computed with integrated gradients (IG), of 24 participants per organ with CTs at T0, T1 and T2 (Methods). **b**, Pearson correlation between the saliency maps of two registered scans, for the three pairs of scans of each participant (red, 72 pairs per organ) and for the T0 scans of two different participants (gray, 276 pairs per organ). **c**, Dice overlap of the 10% most positive voxels for the same pairs, with the dashed line marking the overlap expected by chance. Horizontal lines, medians. Vertical lines, interquartile ranges.

**Extended Data Fig. 7.**
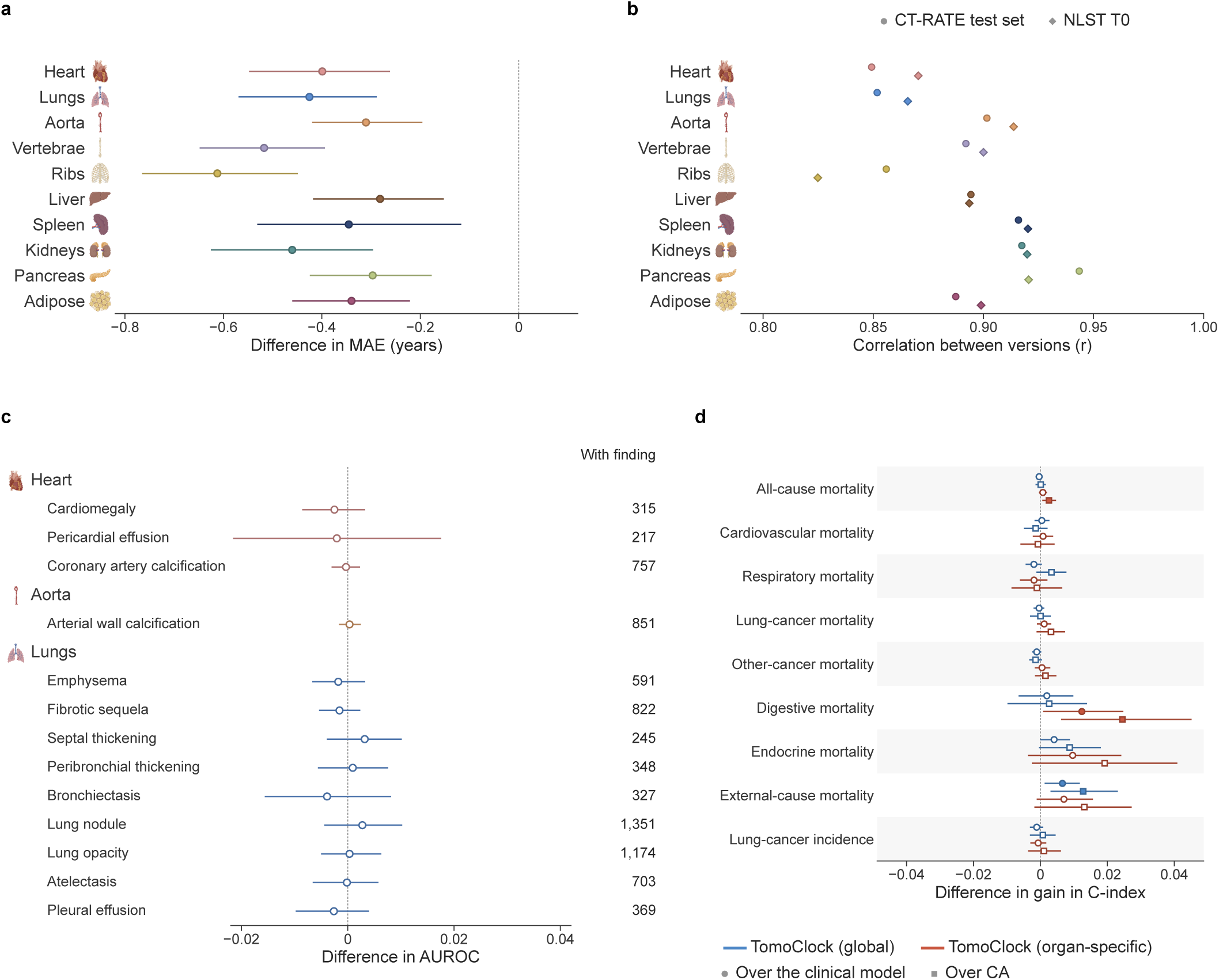
Organ clocks trained without report sentences. Each clock is compared with the same clock retrained without the report loss, as described in Methods. Differences are with minus without the report loss. Error bars, 95% CIs. Filled markers, CIs excluding zero. **a**, Difference in mean absolute error (MAE) in the CT-RATE test set (2,834 to 2,998 volumes per organ), from paired patient-level bootstrap. **b**, Pearson correlation between the organ age gaps of the two versions. Circles, CT-RATE test set. Diamonds, 18,989 NLST participants at T0. **c**, Difference in area under the receiver operating characteristic curve (AUROC) of chronological age (CA) and the matched organ age gap, from tenfold cross-validation grouped by patient, for the 13 findings with an anatomically matched organ, grouped by that organ. Numbers give the scans with the finding. **d**, Difference in the gain in C-index from adding the global TomoClock age gap, blue, or the organ-specific age gap of Fig. 3a, red, to the clinical model, circles, or to CA, squares, in tenfold cross-validation in the NLST prognostic cohort of 18,989 participants. The global TomoClock age of the clocks without the report loss was refitted in the same way (Methods).

**Extended Data Table 1.** Participant characteristics. CT-RATE ages and sex are given per patient at the first volume. Female percentages exclude 2 training patients and 1 validation patient without recorded sex. NLST characteristics are from the baseline questionnaire, and follow-up and events are counted from the T0 CT. The longitudinal cohort is the subset of the prognostic cohort with valid estimates for all ten organs at T0, T1 and T2.

|  | CT-RATE |  |  | NLST |  |
|  | Training | Validation | Test | Prognostic | Longitudinal |
|---|---|---|---|---|---|
| Patients or participants | 17,991 | 1,999 | 1,303 | 18,989 | 12,182 |
| CT volumes analyzed | 41,711 | 4,633 | 2,998 | 18,989 | 36,546 |
| Examinations | 21,708 | 2,409 | 1,562 | 18,989 | 36,546 |
| Age, years, mean (s.d.) | 47.8 (17.1) | 48.0 (17.1) | 47.4 (16.7) | 61.3 (5.0) | 61.2 (4.9) |
| Female, % | 42.5 | 41.8 | 44.4 | 40.7 | 39.7 |
| Scanner manufacturer, % |  |  |  |  |  |
| Philips | 60.9 | 60.1 | 63.1 | – | – |
| Siemens | 34.3 | 35.1 | 32.3 | – | – |
| Philips–Neusoft | 4.8 | 4.8 | 4.7 | – | – |
| Current smoker, % | – | – | – | 48.9 | 47.7 |
| Pack-years, median | – | – | – | 48 | 48 |
| Body mass index, kg m<sup>−2</sup>, mean | – | – | – | 27.6 | 27.4 |
| Race, % |  |  |  |  |  |
| Black | – | – | – | 4.4 | 3.7 |
| Other than White or Black | – | – | – | 3.6 | 3.4 |
| COPD or emphysema, % | – | – | – | 10.5 | 9.8 |
| Diabetes, % | – | – | – | 8.6 | 7.6 |
| Hypertension, % | – | – | – | 33.7 | 31.7 |
| Heart disease, % | – | – | – | 12.7 | 11.9 |
| Stroke, % | – | – | – | 2.7 | 2.6 |
| Prior cancer, % | – | – | – | 4.0 | 3.7 |
| Lung cancer in a first-degree relative, % | – | – | – | 22.1 | 22.3 |
| Follow-up from T0, years, median | – | – | – | 12.3 | 12.3 |
| Follow-up for lung-cancer diagnosis, years, median | – | – | – | 6.6 | 6.6 |
| Deaths, *n* |  |  |  |  |  |
| All causes | – | – | – | 3,598 | 1,919 |
| Cardiovascular | – | – | – | 859 | 464 |
| Respiratory | – | – | – | 518 | 282 |
| Lung cancer | – | – | – | 801 | 399 |
| Other cancer | – | – | – | 740 | 418 |
| Digestive | – | – | – | 92 | 47 |
| Endocrine, nutritional and metabolic | – | – | – | 83 | 45 |
| External causes | – | – | – | 147 | 67 |
| Lung-cancer diagnoses, *n* | – | – | – | 757 | 274 |

## Notes

### Author Declarations

The National Lung Screening Trial (NLST) was approved by the institutional review board of each participating center, and its participants gave written informed consent. CT-RATE and NLST data are de-identified and were used under their data-use agreements. NLST clinical data were obtained through the National Cancer Institute Cancer Data Access System under project NLST-1359. The analyses of CT-RATE and NLST used only de-identified data and involved no contact with participants. The analysis of the hospital cohort was conducted under two protocols approved by the Institutional Review Board of Houston Methodist, PRO00037760 (Multi-Modal AI to Predict Cardiovascular Risk), which covers the analysis of the images together with clinical data, and PRO00025790 (Cardiovascular Disease Health System Registry), which covers the registry that provides the diagnoses and the outcomes. Both are retrospective reviews of records collected in routine care, for which the review board waived informed consent and HIPAA authorization. The hospital cohort was restricted to examinations on or after 22 May 2016, the first date covered by the imaging protocol, and to patients aged 18 years or older at the examination, as both protocols specify.

