## Supplementary Information for "Multimodal organ aging clocks from routine chest computed tomography"

### Supplementary Information for
### Multimodal organ aging clocks from routine chest computed tomography


Anqi Li[1,*], Zhixuan Ge[1,*], Jiarong Qian[1], Kexin Geng[1], Hanwen Xu[2], Mohammad Alkhaleefah[3], Budhaditya Bose[3], Khurram Nasir[3,4], Sadeer Al-Kindi[3,†], Wei Qiu[1,†]

[1]Department of Electrical and Computer Engineering, Rice University, Houston, TX, USA.
[2]University of Pennsylvania, Philadelphia, PA, USA.
[3]Houston Methodist DeBakey Heart & Vascular Center, Houston, TX, USA.
[4]Houston Methodist–Rice Digital Health Institute, Houston, TX, USA.
[*]These authors contributed equally. [†]Corresponding authors.


This file contains Supplementary Fig. 1, the organ-level R/P/A sequences across the three screening CTs, Supplementary Tables 1–7, which report the missing clinical covariates, the age correction of the organ age gaps, the full specification of the clinical model with the global TomoClock age gap, the architecture and training settings of the organ clocks, the characteristics of the hospital outcome cohort and the prognostic value of TomoClock by CAC score in that cohort.

#### Supplementary figures

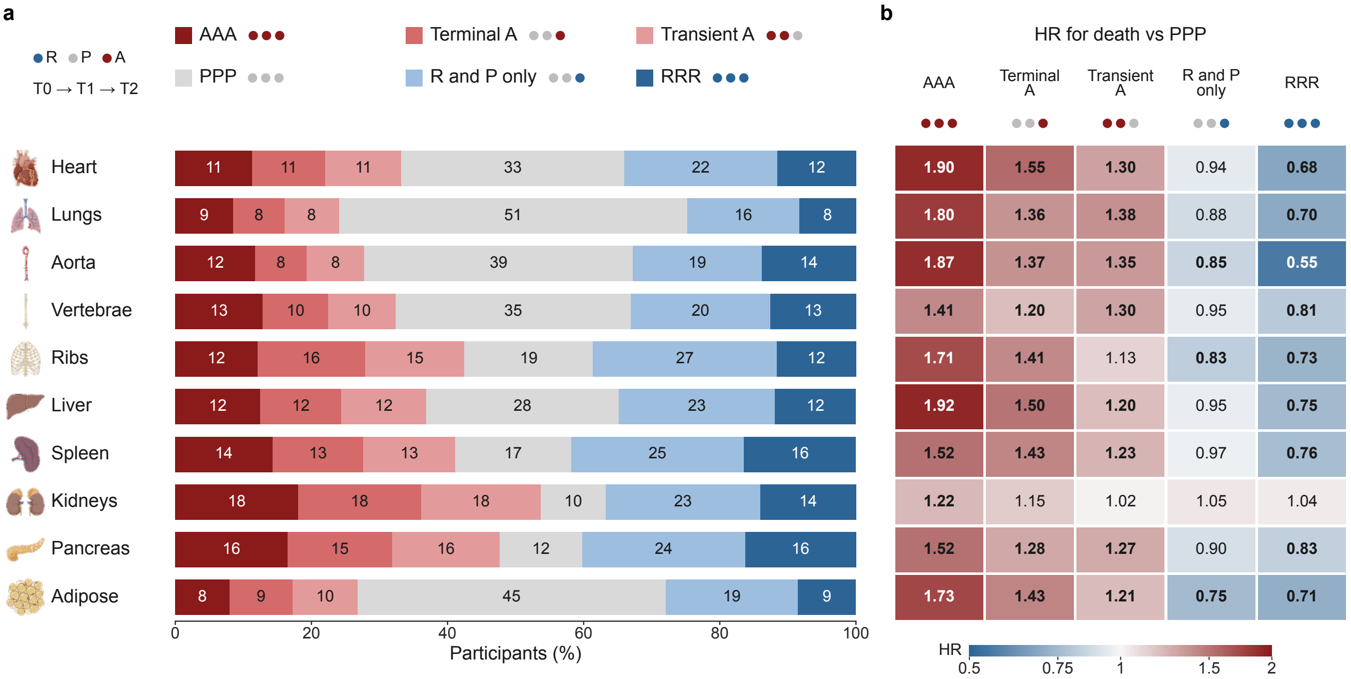


**Supplementary Fig. 1 Organ-level R/P/A sequences across three screening CTs.** NLST participants with valid estimates for all ten organs at T0, T1 and T2. At each visit, each organ is Resilient (R, gap below $-5$ years), Proportionate (P) or Accelerated (A, gap above $+5$ years), and letters give the states at T0, T1 and T2. The dots show one example sequence of each group in blue (R), gray (P) and red (A). **a**, Distribution of the sequences of each organ (12,182 participants), grouped as AAA, terminal A (A at T2 but not at every visit, such as PPA or APA), transient A (A at T0 or T1 but not at T2, such as AAP or APP), PPP, R and P only (such as PPR or RPR), and RRR. Numbers give percentages of at least 6%. **b**, Hazard ratios (HRs) for all-cause mortality after the T2 CT for each sequence group relative to PPP, from one Cox model per organ adjusted for chronological age (12,181 participants, 1,919 deaths). Bold, 95% CI excluding 1.

### Supplementary tables

**Supplementary Table 1 Missing clinical covariates.** NLST participants linked to the outcome and covariate files with valid estimates for all ten organs at T0 ($n = 19{,}557$). CA, sex and current smoking were complete. Participants with any missing covariate were excluded, leaving the 18,989 participants of the prognostic cohort.

| Covariate | Missing, $n$ | % |
|---|---:|---:|
| Pack-years | 0 | 0.00 |
| Cigarettes per day | 0 | 0.00 |
| Smoking duration | 0 | 0.00 |
| Years since quitting | 111 | 0.57 |
| Body mass index | 56 | 0.29 |
| Race | 59 | 0.30 |
| Education | 37 | 0.19 |
| COPD or emphysema | 18 | 0.09 |
| Diabetes | 17 | 0.09 |
| Hypertension | 18 | 0.09 |
| Heart disease | 46 | 0.24 |
| Stroke | 16 | 0.08 |
| Prior cancer | 10 | 0.05 |
| Lung cancer in a first-degree relative | 239 | 1.22 |
| At least one covariate | 568 | 2.90 |

**Supplementary Table 2 Age correction of the organ age gaps.** The organ age gap is $G_o^{\mathrm{res}} = (\widehat{A}_o - A) - (a_o + b_o A)$, with $A$ the CA in years and $a_o$, $b_o$ estimated by least squares on all organ-valid scans of each cohort: the CT-RATE test volumes and the NLST T0 scans. The NLST coefficients were also applied at T1 and T2. The global TomoClock age is $-1.45 + 0.169\,\widehat{A}_{\mathrm{heart}} + 0.227\,\widehat{A}_{\mathrm{lungs}} + 0.168\,\widehat{A}_{\mathrm{aorta}} + 0.157\,\widehat{A}_{\mathrm{vertebrae}} - 0.024\,\widehat{A}_{\mathrm{ribs}} + 0.023\,\widehat{A}_{\mathrm{liver}} - 0.033\,\widehat{A}_{\mathrm{spleen}} + 0.053\,\widehat{A}_{\mathrm{kidneys}} - 0.004\,\widehat{A}_{\mathrm{pancreas}} + 0.294\,\widehat{A}_{\mathrm{adipose}}$ (least squares in the CT-RATE validation set; Methods), and its row uses the scans with all ten organs valid.

| | CT-RATE test set | | | NLST T0 | | |
|---|---|---|---|---|---|---|
| Organ | Scans, $n$ | $a_o$ (years) | $b_o$ | Scans, $n$ | $a_o$ (years) | $b_o$ |
| Heart | 2,998 | 5.57 | −0.1173 | 25,749 | 4.88 | −0.1540 |
| Lungs | 2,998 | 4.30 | −0.0947 | 25,790 | 6.91 | −0.1742 |
| Aorta | 2,993 | 5.14 | −0.1123 | 25,758 | −0.49 | −0.0462 |
| Thoracic vertebrae | 2,998 | 6.44 | −0.1318 | 25,758 | 8.11 | −0.2087 |
| Ribs | 2,976 | 8.76 | −0.1828 | 25,675 | 13.17 | −0.3564 |
| Liver | 2,997 | 8.32 | −0.1769 | 25,724 | 12.06 | −0.2847 |
| Spleen | 2,967 | 11.23 | −0.2411 | 25,616 | 17.84 | −0.3511 |
| Kidneys | 2,834 | 13.91 | −0.2924 | 21,226 | 20.81 | −0.4344 |
| Pancreas | 2,880 | 13.95 | −0.3016 | 21,830 | 14.24 | −0.3424 |
| Adipose tissue | 2,998 | 4.32 | −0.0898 | 25,802 | 3.56 | −0.1480 |
| Global TomoClock age | 2,747 | 3.93 | −0.0845 | 19,647 | 3.21 | −0.1218 |

**Supplementary Table 3 Coefficients of the clinical model with the global TomoClock age gap.** Cox models fitted in the full NLST prognostic cohort (18,989 participants, follow-up from the T0 CT), with deaths from other causes censored in the cause-specific models. Continuous predictors and the global TomoClock age gap are standardized with the constants in Supplementary Table 4. $\bar{x}$, mean of each predictor in the cohort (prevalence for binary predictors). The predicted risk by time $t$ is $1 - S_0(t)^{\exp\{\sum_k \beta_k (x_k - \bar{x}_k)\}}$, with the baseline survival $S_0(t)$ at the mean predictor profile given below.

| | | Mortality | | | | | |
|---|---|---|---|---|---|---|---|
| | | All-cause | | Cardiovascular | | Respiratory | |
| Predictor | $\bar{x}$ | $\beta$ | s.e. | $\beta$ | s.e. | $\beta$ | s.e. |
| Age (per s.d.) | 0.0000 | 0.4270 | 0.0232 | 0.4513 | 0.0456 | 0.5017 | 0.0599 |
| Male sex | 0.5928 | 0.3574 | 0.0374 | 0.4286 | 0.0774 | 0.1473 | 0.0944 |
| Current smoking | 0.4887 | 0.4027 | 0.0513 | 0.6002 | 0.1050 | 0.4426 | 0.1272 |
| Pack-years (per s.d.) | 0.0000 | −0.0301 | 0.0682 | −0.0181 | 0.1082 | −0.0103 | 0.1214 |
| Cigarettes per day (per s.d.) | 0.0000 | 0.1541 | 0.0711 | 0.1010 | 0.1123 | 0.1699 | 0.1328 |
| Smoking duration (per s.d.) | 0.0000 | 0.1404 | 0.0428 | 0.0940 | 0.0728 | 0.3202 | 0.0895 |
| Years since quitting (per s.d.) | 0.0000 | −0.0905 | 0.0318 | 0.0026 | 0.0610 | 0.0105 | 0.0796 |
| Body mass index (per s.d.) | 0.0000 | −0.0614 | 0.0187 | 0.0555 | 0.0358 | −0.2061 | 0.0506 |
| Race: Black | 0.0439 | 0.3497 | 0.0764 | 0.6950 | 0.1345 | −0.0828 | 0.2584 |
| Race: other | 0.0363 | −0.2194 | 0.0928 | 0.1017 | 0.1603 | −0.8254 | 0.3168 |
| Education level (per s.d.) | 0.0000 | −0.1191 | 0.0168 | −0.1164 | 0.0339 | −0.1717 | 0.0436 |
| Education: other | 0.0177 | 0.1651 | 0.1235 | −0.0001 | 0.2767 | −0.6537 | 0.4717 |
| COPD or emphysema | 0.1054 | 0.5067 | 0.0436 | 0.2453 | 0.0960 | 1.3805 | 0.0924 |
| Diabetes | 0.0864 | 0.5724 | 0.0494 | 0.6652 | 0.0915 | 0.4485 | 0.1426 |
| Hypertension | 0.3375 | 0.1092 | 0.0358 | 0.2428 | 0.0718 | 0.1177 | 0.0924 |
| Heart disease | 0.1268 | 0.3182 | 0.0428 | 0.6659 | 0.0787 | 0.3290 | 0.1098 |
| Stroke | 0.0269 | 0.2094 | 0.0790 | 0.5987 | 0.1295 | 0.1671 | 0.1995 |
| Prior cancer | 0.0404 | 0.1868 | 0.0768 | 0.0013 | 0.1706 | −0.3206 | 0.2246 |
| Lung cancer in a first-degree relative | 0.2213 | 0.0718 | 0.0395 | 0.1145 | 0.0796 | 0.0105 | 0.1036 |
| Global TomoClock age gap (per s.d.) | 0.0000 | 0.2832 | 0.0181 | 0.3829 | 0.0368 | 0.4894 | 0.0483 |
| Baseline survival $S_0$, 5 years | | | 0.9692 | | 0.9925 | | 0.9986 |
| Baseline survival $S_0$, 10 years | | | 0.8950 | | 0.9768 | | 0.9906 |
| Events, $n$ | | | 3,598 | | 859 | | 518 |

**Supplementary Table 4 Standardization constants.** Mean and s.d. in the NLST prognostic cohort (18,989 participants) used to standardize continuous predictors and organ age gaps, $z = (x - \text{mean})/\text{s.d.}$ Years since quitting is zero for current smokers. Education levels with the answer ‘other’ are coded by a separate indicator and set to the median level.

| Variable | Mean | s.d. |
| --- | ---: | ---: |
| Age (years) | 61.333 | 4.972 |
| Pack-years | 55.700 | 23.751 |
| Cigarettes per day | 28.318 | 11.297 |
| Smoking duration (years) | 39.804 | 7.327 |
| Years since quitting | 3.721 | 5.014 |
| Body mass index ($\text{kg m}^{-2}$) | 27.605 | 4.884 |
| Education level (1–7) | 4.674 | 1.533 |
| Heart age gap (years) | −0.088 | 6.429 |
| Lungs age gap (years) | 0.041 | 4.977 |
| Aorta age gap (years) | −0.205 | 6.178 |
| Thoracic vertebrae age gap (years) | −0.123 | 6.493 |
| Ribs age gap (years) | −0.272 | 7.685 |
| Liver age gap (years) | −0.031 | 6.980 |
| Spleen age gap (years) | −0.562 | 8.649 |
| Kidneys age gap (years) | 0.017 | 9.827 |
| Pancreas age gap (years) | −0.234 | 9.969 |
| Adipose tissue age gap (years) | −0.032 | 5.425 |
| Global TomoClock age gap (years) | −0.016 | 4.481 |

**Supplementary Table 5 Architecture and training settings of the organ clocks.** The same settings were used for all ten organs; organ crops are described in Methods.

| Component | Setting |
| --- | --- |
| Encoder | Three-dimensional Swin Transformer (MONAI) |
| Patch size | $2 \times 2 \times 2$ voxels |
| Embedding dimension | 48 |
| Stages | Four, with two blocks each |
| Attention heads | 3, 6, 12 and 24 |
| Window size | $7 \times 7 \times 7$ |
| Initialization | MONAI self-supervised Swin checkpoint |
| Mask-guided readout | |
| Spatial bins per scale | At most $16^3$, within the organ mask |
| Projection | 192 dimensions |
| Organ query | Six-head cross-attention and a feed-forward block |
| Age head | Two-layer perceptron, 256 hidden units, dropout 0.1 |
| Projection head | 128-dimensional embedding |
| Age loss | Smooth-L1, transition 1 year |
| Report loss | Multi-positive InfoNCE, temperature 0.1 |
| Optimizer | AdamW, learning rate $10^{-4}$ for all modules, weight decay 0.01 |
| Schedule | 2-epoch warm-up, then cosine decay |
| Batch size | 8 |
| Epochs | 20 |
| Augmentation | Random integer translations of up to ±8 voxels per axis |
| Precision | bf16 |
| Random seed | 17 |
| Checkpoint selection | Lowest MAE on the validation set |

**Supplementary Table 6 Characteristics of the hospital outcome cohort.** Patients followed from their earliest registry-linked CAC CT (Methods), $n = 21{,}565$. Characteristics at the CT; diabetes recorded before the CT. Tobacco smoking, antihypertensive medication and statin use were missing for fewer than 10 patients. Follow-up began 30 days after the CT.

| Characteristic | Value |
| --- | --- |
| Age, years, mean (s.d.) | 58.8 (10.7) |
| Age, years, median (interquartile range) | 59.5 (51.1–66.8) |
| Women, $n$ (%) | 10,313 (47.8) |
| CAC score (Agatston), % | |
| 0 | 44.9 |
| 1–99 | 31.1 |
| 100–399 | 13.3 |
| ≥400 | 10.7 |
| Diabetes, $n$ (%) | 2,705 (12.5) |
| Tobacco smoking, $n$ (%) | 4,123 (19.1) |
| Antihypertensive medication, $n$ (%) | 9,272 (43.0) |
| Statin use, $n$ (%) | 7,106 (33.0) |
| Follow-up, years, median (interquartile range) | 3.1 (1.7–5.0) |
| Person-years | 74,875 |
| Events, $n$ | |
| Heart failure | 535 |
| Deaths | 114 |
| Myocardial infarction | 267 |
| Atrial fibrillation | 828 |

**Supplementary Table 7 Prognostic value of TomoClock by CAC score in the hospital cohort.** Patients of the hospital outcome cohort with a CAC score of zero or above zero. HRs from Cox models adjusted for CA, with one age gap or the number of aged organs per model; organ age gaps, their s.d. and aged organs (age gap above +5 years, of six organs) as in the whole cohort. C-index, cross-validated; gain, change in C-index when the global TomoClock age gap was added. All-cause mortality was not modeled (11 deaths among patients with a CAC score of zero).

| | Heart failure | | Myocardial infarction | |
| --- | --- | --- | --- | --- |
| | CAC = 0 | CAC > 0 | CAC = 0 | CAC > 0 |
| Patients, $n$ | 9,584 | 11,669 | 9,623 | 11,779 |
| Events, $n$ | 125 | 410 | 62 | 205 |
| HR per s.d. of the age gap (95% CI) | | | | |
| Global | 1.46 (1.22–1.75) | 1.44 (1.30–1.60) | 1.49 (1.17–1.91) | 1.38 (1.20–1.60) |
| Heart | 1.35 (1.13–1.62) | 1.37 (1.24–1.52) | 1.33 (1.04–1.71) | 1.44 (1.25–1.65) |
| Lungs | 1.23 (1.03–1.47) | 1.26 (1.14–1.40) | 1.38 (1.08–1.76) | 1.25 (1.09–1.44) |
| Aorta | 1.49 (1.24–1.78) | 1.34 (1.22–1.47) | 1.14 (0.89–1.47) | 1.21 (1.06–1.37) |
| Thoracic vertebrae | 1.18 (0.99–1.39) | 1.36 (1.22–1.50) | 1.18 (0.94–1.49) | 1.23 (1.07–1.41) |
| Ribs | 1.32 (1.11–1.57) | 1.24 (1.12–1.38) | 1.18 (0.94–1.50) | 1.19 (1.03–1.38) |
| Adipose tissue | 1.33 (1.10–1.59) | 1.19 (1.06–1.33) | 1.49 (1.16–1.92) | 1.20 (1.03–1.39) |
| HR by number of aged organs (95% CI) | | | | |
| Per additional aged organ | 1.22 (1.09–1.36) | 1.23 (1.17–1.31) | 1.26 (1.09–1.45) | 1.17 (1.08–1.27) |
| 1–2 versus none | 1.47 (0.98–2.20) | 1.30 (1.02–1.67) | 0.88 (0.50–1.53) | 1.08 (0.78–1.49) |
| ≥3 versus none | 2.10 (1.34–3.29) | 2.26 (1.75–2.92) | 2.04 (1.17–3.57) | 1.61 (1.14–2.28) |
| C-index (95% CI) | | | | |
| CA | 0.672 (0.616–0.732) | 0.691 (0.663–0.719) | 0.665 (0.601–0.722) | 0.626 (0.584–0.668) |
| CA and global age gap | 0.701 (0.649–0.752) | 0.717 (0.692–0.744) | 0.702 (0.631–0.770) | 0.647 (0.609–0.689) |
| Gain | 0.029 (0.005 to 0.053) | 0.026 (0.013 to 0.039) | 0.038 (−0.009 to 0.086) | 0.021 (−0.006 to 0.052) |
